# GLP- and CAP-aligned validation and 19-month longitudinal performance of automated electrochemiluminescence immunoassays for six human serum reproductive hormones (FSH, LH, estradiol, progesterone, testosterone, and prolactin)

**DOI:** 10.64898/2026.12.17.26370700

**Authors:** Ying Wang, Feilin Wu, Wuyu Li, Hongjuan Wang, Kaitong Li

## Abstract

**Objectives:** Commercial in vitro diagnostic (IVD) immunoassays used as clinical trial biomarkers require fit-for-purpose verification bridging Good Laboratory Practice (GLP) bioanalysis and College of American Pathologists (CAP) accreditation standards, including multi-month frozen serum stability, lot-to-lot quality control (QC), and relocation bridging. We validated six automated electrochemiluminescence immunoassays (ECLIA)—FSH, LH, estradiol (E2), progesterone (P), testosterone (T), and prolactin (PRL)—on a Roche cobas e 411 analyzer.

**Design and methods:** Five-day, two-analyst precision and accuracy (PreciControl Universal PC U1/PC U2, n = 15/level), 10-fold dilution linearity (E2, P, PRL; n = 5), facility relocation bridging (Run 26; n = 3/level), 19-month longitudinal QC across 27 valid runs and three QC lots, and authentic human serum stability (n = 5 donors/cohort) at ambient temperature (24 h), −15 to −30 °C, −60 to −90 °C, and post-freeze–thaw storage were evaluated under GLP/CAP-aligned criteria.

**Results:** All six assays met precision (intra-assay %CV 0.19%–6.49%; inter-assay %CV 1.18%–4.98%, limit ≤10%) and accuracy (100% within target ranges). All 572 longitudinal QC determinations passed across 19 months. Relocation bridging met criteria (%CV 0.06%–3.71%), and 10-fold dilution achieved %CV 1.95%–2.24%. Authentic sera remained stable (≥67% donors within ±25%) for 24 h ambient, 182–196 d (FSH, LH, E2, PRL) and 231–233 d (P, T) at −15 to −30 °C and −60 to −90 °C, and 91–138 d after one freeze–thaw cycle.

**Conclusions:** This GLP/CAP-aligned six-hormone ECLIA panel demonstrates robust precision, multi-lot continuity, relocation reliability, and extended frozen serum stability for regulated endocrine trials.

## 1. Introduction

Quantitative measurement of circulating reproductive hormones—follicle-stimulating hormone (FSH), luteinizing hormone (LH), estradiol (E2), progesterone (P), testosterone (T), and prolactin (PRL)—is central to clinical endocrinology, reproductive medicine, and pharmaceutical development [1–3]. In clinical trials evaluating gonadotropin-releasing hormone (GnRH) analogs, fertility therapeutics, hormone replacement regimens, endocrine-active oncology agents, and central nervous system drugs affecting the hypothalamic–pituitary–gonadal (HPG) axis, these six analytes serve as primary pharmacodynamic (PD) biomarkers or safety monitoring endpoints [2–4]. Reliable longitudinal quantification across multi-center, multi-year clinical studies is therefore essential to support dose selection, efficacy assessment, and regulatory submissions.

Automated electrochemiluminescence immunoassays (ECLIAs), such as the Roche Elecsys panel on the cobas e 411 platform, are widely deployed in clinical laboratories because they combine broad analytical measuring ranges, rapid turnaround times, minimal sample volumes, and high analytical precision [5–7]. However, when commercial in vitro diagnostic (IVD) assays are adopted as clinical trial biomarker methods inside regulated bioanalytical facilities operating under U.S. Food and Drug Administration (FDA) Good Laboratory Practice (21 CFR Part 58) [8], China National Medical Products Administration (NMPA) GLP [9], or the CFDI/NMPA Guideline for the Management of Bioanalytical Laboratories for Drug Clinical Trials [10], relying solely on manufacturer package insert claims is insufficient. Regulatory bioanalytical frameworks—including the fit-for-purpose biomarker paradigm [11,12] and FDA/ICH bioanalytical guidance [13,14]—as well as clinical laboratory accreditation standards from the Clinical and Laboratory Standards Institute (CLSI EP15-A3 and EP06) [15,16] and the College of American Pathologists (CAP) Laboratory Accreditation Program (All Common [COM] and Chemistry and Toxicology [CHM] Checklists) [17] require laboratory-specific verification of precision, accuracy, dilution linearity, lot-to-lot quality control (QC) continuity, post-relocation instrument re-verification, and authentic matrix stability under the exact storage conditions used in clinical trials.

Three practical gaps commonly arise when translating commercial reproductive hormone IVD kits into regulated clinical bioanalysis. First, package inserts typically document frozen serum stability only at −20 °C for short to intermediate intervals (often 1 to 6 months) and rarely provide comparative dual-temperature data at both −20 °C (−15 °C to −30 °C) and −80 °C (−60 °C to −90 °C) or verify stability after a freeze–thaw cycle followed by several months of subsequent frozen storage—a routine workflow when clinical trial samples undergo incurred sample reanalysis or secondary biomarker testing [18–20]. Second, endogenous sex steroids such as P and T exhibit marked sex- and cycle-dependent concentration differences, meaning that unscreened blank donor sera may fall below the lower limit of quantification (LLOQ) and confound stability evaluations unless donor cohorts are deliberately selected above the LLOQ [2,21]. Third, multi-year clinical trials inevitably encounter reagent and quality control (QC) lot transitions as well as occasional laboratory relocations; empirical long-term QC datasets documenting inter-lot drift and CAP-aligned post-relocation analytical continuity remain sparse in the peer-reviewed literature [17,22,23].

In this study, we report a comprehensive GLP- and CAP-aligned validation of six automated Elecsys ECLIA assays (FSH, LH, E2, P, T, and PRL) on a cobas e 411 analyzer conducted over 19 months (November 2023 to June 2025). Beyond 5-day multi-analyst precision and accuracy and 10-fold dilution linearity, we present (i) 19-month longitudinal QC tracking across 27 valid runs and three PreciControl Universal lots (572 total QC determinations), (ii) a formal facility relocation bridging evaluation aligned with CAP instrument-relocation verification expectations, and (iii) dual-temperature (−15 °C to −30 °C and −60 °C to −90 °C) authentic human serum stability extending up to 182–233 days, including freeze–thaw plus 91–138 days post-thaw frozen storage. We also highlight two practical bioanalytical lessons—endogenous LLOQ screening for P/T stability cohorts and paired QC tracking to distinguish inter-lot calibration shifts from true analyte degradation.

## 2. Materials and methods

### 2.1 Quality system, regulatory compliance, and study timeline

This validation study was conducted at JOINN (Beijing) Testing Technology Co., Ltd. under a quality management system compliant with U.S. FDA Good Laboratory Practice Regulations (21 CFR Part 58) [8], China NMPA Good Laboratory Practice for Non-Clinical Laboratory Studies (Order No. 34, September 2017) [9], and the CFDI/NMPA Guideline for the Management of Bioanalytical Laboratories for Drug Clinical Trials (September 2025) [10], and technically aligned with the College of American Pathologists (CAP) Laboratory Accreditation Program (All Common and Chemistry and Toxicology Checklists) [17] and CLSI EP15-A3/EP06 guidelines [15,16] to support global multi-regional clinical trials. JOINN Medical Testing Laboratories (Beijing, China) has subsequently achieved CAP accreditation (CAP No. 8992041; laboratory director: Kaitong Li, PhD). The experiments reported here (November 2023–June 2025) predate issuance of this certificate. All procedures followed a pre-approved validation protocol, one formal protocol amendment, and institutional standard operating procedures (SOPs). Independent Quality Assurance Unit (QAU) audits covered the protocol, protocol amendment, experimental execution, raw data, and final validation report; no protocol deviations occurred. Experimental validation spanned November 23, 2023 to June 16, 2025 (28 initiated runs; 27 valid runs; Run 17 terminated prior to completion). Runs 1–25 (November 2023–September 2024) were performed at the original GLP facility (Kechuang 6th Street, Beijing Economic-Technological Development Area [BDA]), and Runs 26–28 (February–June 2025) were performed after relocating the analyzer to the new GLP facility (Ruihe West 1st Road, BDA).

### 2.2 Instrumentation, reagents, calibrators, and quality controls

All analyses were performed on a single Roche cobas e 411 electrochemiluminescence immunoassay analyzer controlled by cobas e 411 software (version 7410850-03-01; Roche Diagnostics GmbH, Mannheim, Germany). Commercial Elecsys reagent kits, calibrators (CalSet), universal controls (PreciControl Universal PC U1 and PC U2), and system consumables (ProCell, CleanCell, and Elecsys SysWash) were supplied by Roche Diagnostics (Shanghai) Co., Ltd. (Table 1). Type I laboratory-grade purified water was produced in-house using Sartorius arium and Hyperpurex Eu-60uf purification systems. System wash solution was prepared by diluting 10 mL Elecsys SysWash in 1 L purified water (stable 14 days at ambient temperature).

**Table 1.** Specifications of the six commercial Roche Elecsys reproductive hormone ECLIAs validated on the cobas e 411 analyzer.

| **Analyte** | **Elecsys Kit (Cat. No.)** | **Measuring Range (Conventional)** | **Measuring Range (SI)** | **Reagent Lots (n)** | **Calibrator Reconst. Stability** |
|---|---|---|---|---|---|
| FSH | Elecsys FSH (11775863122) | 0.100–200.000 mIU/mL | 0.100–200.000 IU/L | 5 | 3 mo (−15 to −30 °C) |
| LH | Elecsys LH (11732234122) | 0.100–200.000 mIU/mL | 0.100–200.000 IU/L | 5 | 3 mo (−15 to −30 °C) |
| E2 | Elecsys Estradiol III (06656021190) | 5.000–3000.000 pg/mL | 18.400–11010.000 pmol/L | 6 | 31 d (−15 to −30 °C) |
| P | Elecsys Progesterone III (07092539190) | 0.050–60.000 ng/mL | 0.159–191.000 nmol/L | 6 | 31 d (−15 to −30 °C) |
| T | Elecsys Testosterone II (05200067190) | 0.025–15.000 ng/mL | 0.087–52.000 nmol/L | 3 | 3 mo (−15 to −30 °C) |
| PRL | Elecsys Prolactin II (03203093190) | 1.000–10000.000 μIU/mL | 0.047–470.000 ng/mL | 4 | 3 mo (−15 to −30 °C) |

*AMR, analytical measuring range; CalSet, calibrator set; ECLIA, electrochemiluminescence immunoassay. All kits and calibrators were manufactured by Roche Diagnostics GmbH and supplied by Roche Diagnostics (Shanghai) Co., Ltd.*

Lyophilized calibrators (FSH CalSet II, LH CalSet II, Estradiol III CalSet, Progesterone III CalSet, Testosterone II CalSet II, and Prolactin II CalSet) were reconstituted in 1.0 mL purified water, equilibrated for at least 15 min, aliquoted, and stored at −15 °C to −30 °C (valid 31 days for E2 and P; 3 months for FSH, LH, T, and PRL per manufacturer instructions). PreciControl Universal levels 1 and 2 (PC U1 and PC U2) were reconstituted in 3.0 mL purified water, equilibrated for at least 30 min, aliquoted, and stored at −15 °C to −30 °C for up to 1 month. Across the 19-month validation, three PreciControl Universal lot pairs were used: Lot 66159090/66159290 (Runs 1–2 and 9–25), Lot 62899990/62900190 (Runs 3–8), and Lot 75463490/75463590 (Runs 26–28). Three to six commercial reagent kit lots per analyte were utilized over the study period (Table 1).

### 2.3 Analytical procedure and run acceptance criteria

Reagent packs were equilibrated to room temperature before loading onto the cobas e 411 reagent rotor. Two-point lot calibration was performed whenever a new reagent lot was introduced, when reagent packs were replaced as required, or if QC drifted out of specification. Each analytical run was bracketed by PC U1 and PC U2 measurements at both the start and end of the sequence (two QC pairs per run). To prevent evaporative concentration bias, all calibrators, QCs, and serum specimens on the sample disk were analyzed within 2 h of loading. Analytical measuring ranges defined by the manufacturer were 0.100–200.000 mIU/mL for FSH and LH, 5.000–3000.000 pg/mL (18.400–11010.000 pmol/L) for E2, 0.050–60.000 ng/mL (0.159–191.000 nmol/L) for P, 0.025–15.000 ng/mL (0.087–52.000 nmol/L) for T, and 1.000–10000.000 μIU/mL (0.047–470.000 ng/mL) for PRL (Table 1). A run was accepted only if all bracketing PC U1 and PC U2 results fell within the lot-specific manufacturer target ranges.

### 2.4 Validation study design

Precision and accuracy: Four vials each of PC U1 and PC U2 were reconstituted, pooled by level, and aliquoted for daily use. Two analysts independently analyzed three replicates per QC level per day across five separate days (Runs 1–4 and 6; n = 15 determinations per QC level per analyte; 180 total determinations). Intra-assay precision (%CV within each run) and inter-assay precision (overall %CV across all 15 replicates) were required to be ≤10%. Accuracy was confirmed by verifying that all individual and mean QC values fell within the lot-specific manufacturer target ranges.

Dilution linearity: Because FSH, LH, and T possess wide analytical measuring ranges that cover typical clinical trial concentrations without dilution, 10-fold dilution linearity was specifically validated for E2, P, and PRL (Run 8) using PC U2 diluted 10-fold in analyte-specific Roche diluents: Diluent MultiAssay for E2, Diluent Estradiol/Progesterone for P, and Diluent Universal for PRL (n = 5 independent replicates per analyte). Acceptance required replicate %CV ≤20% and back-calculated mean concentration within the lot-specific PC U2 target range.

Facility relocation bridging: Following relocation of the cobas e 411 analyzer to the new GLP laboratory in February 2025, a formal post-relocation bridging run (Run 26) was executed in alignment with CAP instrument-relocation verification requirements (COM.40000) [17] by measuring PC U1 and PC U2 in triplicate (n = 3 per level per analyte) using Lot 75463490/75463590. Acceptance required intra-run %CV ≤10% and 100% of replicates within lot-specific target ranges.

Authentic human serum stability: Individual blank human serum specimens from five donors (n = 5 per cohort; single measurement per donor per condition) were used to evaluate authentic matrix stability without exogenous spiking (Clinical Trial Ethics Committee of Zibo Wanjie Cancer Hospital (approval No. 2023-03-26-K01, dated 26 July 2023)). Baseline concentrations were established prior to storage. For FSH, LH, E2, and PRL, aliquots were assessed after 24 h at ambient temperature (10–30 °C), long-term storage at −60 °C to −90 °C (6, 29, 30, 89, 98, and 182 days) and −15 °C to −30 °C (7, 34, 40, 98, and 196 days), and one freeze–thaw cycle (to room temperature) followed by prolonged frozen storage for 91 days at −60 °C to −90 °C or 100 days at −15 °C to −30 °C (the latter benchmarked against a dedicated Run 27 baseline). Because several unscreened sera in the initial cohort had endogenous P and T concentrations below the LLOQ, a second cohort of five human serum donors with quantifiable endogenous P (4.52–14.16 ng/mL) and T (3.53–5.38 ng/mL) was selected (Runs 21–26) and evaluated after 24 h ambient storage, long-term storage at −60 °C to −90 °C (8, 31, 92, and 233 days) and −15 °C to −30 °C (7, 30, 91, and 231 days), and one freeze–thaw cycle followed by 138 days storage at both temperatures. Stability acceptance required run QC compliance and at least 67% (≥4 of 5) individual donor sera within ±25% bias relative to baseline, calculated as %Bias = [(Measured − Baseline) / Baseline] × 100%.

### 2.5 Data acquisition and statistical analysis

Raw concentration outputs were acquired via cobas e 411 software (v7410850-03-01). Descriptive statistics (mean, standard deviation [SD], %CV, and %Bias) were calculated in Microsoft Excel and independently cross-verified in Python (v3.12) across all 35 source report tables with 100% numerical concordance. To compare accuracy and longitudinal QC stability across multiple QC lots with slightly different target windows, individual QC results were additionally normalized as percentages of each lot’s target-range midpoint.

## 3. Results

### 3.1 Five-day multi-analyst precision and accuracy

Across five analytical days conducted by two analysts (n = 15 replicates per QC level per analyte; 180 total measurements), all six hormone assays comfortably met the ≤10% precision criterion and 100% target-range accuracy requirement (Table 2; Fig. 1). Intra-assay %CV ranged from 0.19% to 1.72% for FSH, 0.19% to 1.55% for LH, 0.59% to 6.49% for E2, 0.99% to 2.98% for P, 0.86% to 1.97% for T, and 0.30% to 2.17% for PRL. Inter-assay %CV across all five runs was below 2.25% for five of the six analytes—1.77% / 1.71% (FSH), 1.18% / 1.23% (LH), 2.04% / 1.60% (P), 1.93% / 2.20% (T), and 2.19% / 1.92% (PRL) at PC U1 / PC U2, respectively—and 2.88% / 4.98% for E2, reflecting the inherently higher low-end variance of competitive steroid immunoassays (Fig. 1A). Normalized to lot-specific target midpoints, 5-day mean recoveries spanned 93.8% to 106.1% across all 12 analyte-level combinations, sitting squarely near the center of the manufacturer target bands (Fig. 1B). Full run-by-run precision data are provided in Supplementary Tables S7–S8.

**Fig. 1.**
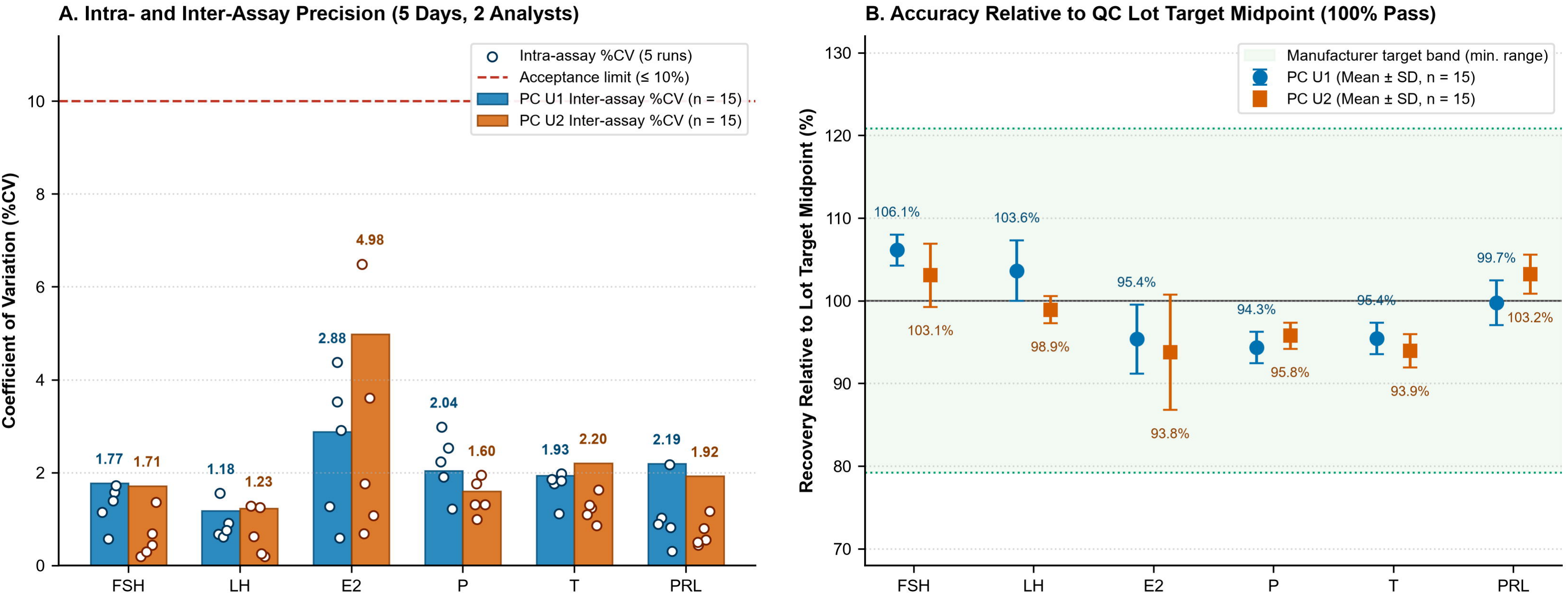
Five-day multi-analyst precision and accuracy of the six reproductive hormone ECLIAs on the Roche cobas e 411 analyzer. (A) Inter-assay %CV (bars, n = 15 replicates across 5 days and 2 analysts) and individual run intra-assay %CV (open circles, 5 runs per QC level) for PC U1 and PC U2 relative to the ≤10% acceptance limit (dashed red line). (B) Five-day mean ± SD recoveries normalized to each QC lot’s target-range midpoint (100% solid line), illustrating 100% compliance well within the manufacturer target band (green shaded region).

**Table 2.** Five-day, two-analyst intra- and inter-assay precision and accuracy of PreciControl Universal levels 1 and 2 (PC U1 and PC U2).

| **Analyte (Unit)** | **QC Level** | **5-Day Mean ± SD (n = 15)** | **Intra-Assay %CV Range (5 Runs)** | **Inter-Assay %CV (n = 15)** | **Accuracy Status** |
|---|---|---|---|---|---|
| FSH (mIU/mL) | PC U1 | 26.32 ± 0.47 | 0.57%–1.72% | 1.77% | Pass (100% in range) |
|  | PC U2 | 51.89 ± 0.89 | 0.19%–1.36% | 1.71% | Pass (100% in range) |
| LH (mIU/mL) | PC U1 | 11.22 ± 0.13 | 0.61%–1.55% | 1.18% | Pass (100% in range) |
|  | PC U2 | 49.83 ± 0.61 | 0.19%–1.28% | 1.23% | Pass (100% in range) |
| E2 (pg/mL) | PC U1 | 90.24 ± 2.60 | 0.59%–4.37% | 2.88% | Pass (100% in range) |
|  | PC U2 | 481.08 ± 23.96 | 0.68%–6.49% | 4.98% | Pass (100% in range) |
| P (ng/mL) | PC U1 | 7.37 ± 0.15 | 1.22%–2.98% | 2.04% | Pass (100% in range) |
|  | PC U2 | 18.71 ± 0.30 | 0.99%–1.94% | 1.60% | Pass (100% in range) |
| T (ng/mL) | PC U1 | 5.71 ± 0.11 | 1.11%–1.97% | 1.93% | Pass (100% in range) |
|  | PC U2 | 2.35 ± 0.05 | 0.86%–1.63% | 2.20% | Pass (100% in range) |
| PRL (μIU/mL) | PC U1 | 242.35 ± 5.29 | 0.30%–2.17% | 2.19% | Pass (100% in range) |
|  | PC U2 | 914.87 ± 17.58 | 0.44%–1.16% | 1.92% | Pass (100% in range) |

*Acceptance criteria: intra-assay and inter-assay %CV ≤10%, and all individual/mean results within lot-specific manufacturer target ranges (Runs 1–2: Lot 66159090/66159290; Runs 3–5: Lot 62899990/62900190).*

### 3.2 Nineteen-month longitudinal QC performance across three QC lots

Between November 2023 and June 2025, 27 valid analytical runs were completed (Run 17 was terminated prior to completion). Across all runs in which each analyte was scheduled (22 runs for FSH and LH; 23 for E2 and PRL; 26 for T; 27 for P), 100.0% of all 572 bracketing QC determinations (286 PC U1/U2 pairs) fell within their lot-specific manufacturer target ranges (Table 3; Fig. 2; Supplementary Tables S1–S6). Longitudinal Levey–Jennings plots normalized to lot midpoints revealed stable analytical behavior across three PreciControl Universal lot transitions and three to six reagent kit lots per analyte (Fig. 2). Within the largest single QC lot span (Lot 66159090/66159290, up to 19 runs over 10 months), long-term between-run %CV remained tightly controlled for FSH (2.78%–3.56%), P (2.94%–3.14%), PRL (2.23%–2.94%), and E2 PC U1 (3.85%), while modestly higher dispersion was observed for LH (5.16%–5.51%), T (4.50%–6.21%), and E2 PC U2 (5.77%).

**Fig. 2.**
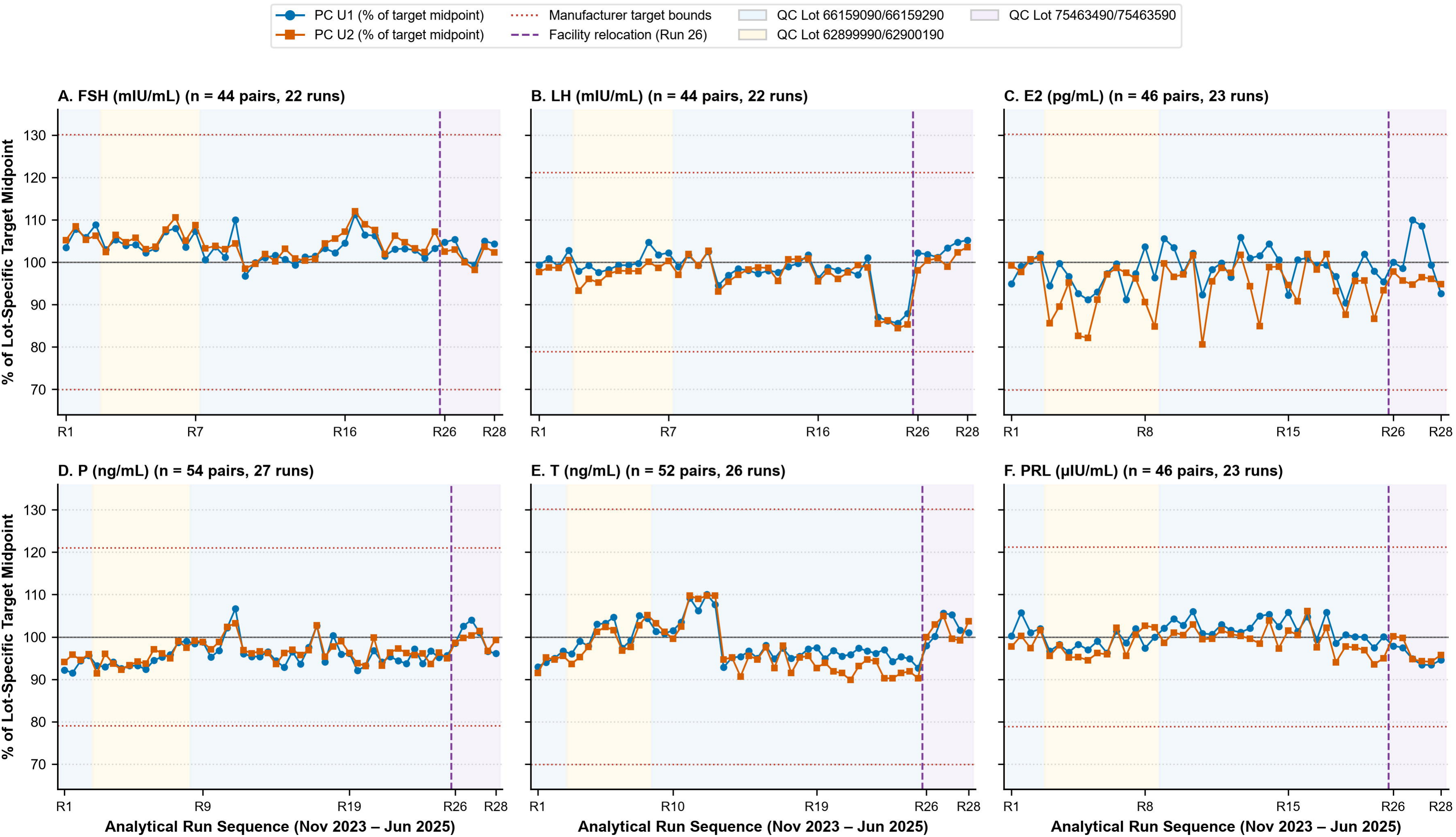
Nineteen-month longitudinal Levey–Jennings QC charts for (A) FSH, (B) LH, (C) E2, (D) P, (E) T, and (F) PRL across 27 valid runs (November 2023–June 2025; 572 total QC determinations). Bracketing PC U1 (blue circles) and PC U2 (orange squares) values are normalized to lot-specific manufacturer target midpoints across three PreciControl Universal lots (background shading). Vertical dashed purple lines indicate facility relocation prior to Run 26; dotted red lines denote manufacturer target bounds.

**Table 3.** Nineteen-month longitudinal bracketing QC performance across 27 valid analytical runs and three PreciControl Universal lots.

| **Analyte (Unit)** | **Valid Runs / Pairs** | **Lot 66159090/66159290 U1 / U2 %CV (% Mid)** | **Lot 62899990/62900190 U1 / U2 %CV (% Mid)** | **Lot 75463490/75463590 U1 / U2 %CV (% Mid)** | **Overall Pass Rate** |
|---|---|---|---|---|---|
| FSH (mIU/mL) | 22 / 44 | 3.23% (103.3%) / 3.02% (104.2%) | 1.95% (104.8%) / 2.45% (105.8%) | 2.54% (103.2%) / 2.07% (101.6%) | 100% (88/88) |
| LH (mIU/mL) | 22 / 44 | 4.91% (97.2%) / 5.27% (96.5%) | 2.23% (100.0%) / 2.22% (97.5%) | 1.59% (103.1%) / 2.02% (100.7%) | 100% (88/88) |
| E2 (pg/mL) | 23 / 46 | 3.88% (99.2%) / 5.71% (95.9%) | 3.95% (96.1%) / 6.64% (90.9%) | 6.46% (101.5%) / 1.19% (95.9%) | 100% (92/92) |
| P (ng/mL) | 27 / 54 | 3.24% (96.0%) / 2.58% (96.7%) | 2.38% (94.6%) / 2.37% (94.9%) | 3.25% (99.8%) / 1.62% (99.3%) | 100% (108/108) |
| T (ng/mL) | 26 / 52 | 4.61% (97.7%) / 6.11% (96.1%) | 3.40% (101.0%) / 3.75% (99.4%) | 2.93% (101.9%) / 2.41% (101.7%) | 100% (104/104) |
| PRL (μIU/mL) | 23 / 46 | 2.35% (102.1%) / 2.88% (99.4%) | 1.92% (98.4%) / 3.25% (97.8%) | 2.07% (95.3%) / 2.86% (96.5%) | 100% (92/92) |

*Each valid run included two bracketing QC pairs (start and end of sequence). % Mid denotes lot mean expressed as percentage of the lot-specific manufacturer target-range midpoint. Total determinations: 572 (286 QC pairs), 100.0% pass.*

Importantly, visual inspection of the Levey–Jennings trajectories pinpointed subtle, synchronized reagent-lot calibration shifts that remained well inside manufacturer bounds but directly explained minor directional drifts in paired stability runs. Specifically, LH PC U1/U2 shifted downward by ∼12% in Runs 20 and 25 (mean ∼86% of lot midpoint vs. ∼98% in Runs 9–19; Fig. 2B), and T shifted upward by ∼8%–10% upon transitioning to the new reagent and QC lot in Run 26 (Fig. 2E). These longitudinal QC signatures provide critical context for interpreting multi-month serum stability data (Section 3.4).

### 3.3 Facility relocation bridging and 10-fold dilution linearity

After relocating the cobas e 411 analyzer to the new GLP facility in February 2025, the bridging evaluation (Run 26, n = 3 per level) passed all criteria across all six hormones (Table 4; Fig. 3A; Supplementary Table S9). Intra-run %CV ranged from 0.59% to 2.92% at PC U1 and 0.06% to 3.71% at PC U2 (all well below the ≤10% threshold), with mean recoveries of 97.6% to 107.1% of the Lot 75463490/75463590 target midpoints.

**Fig. 3.**
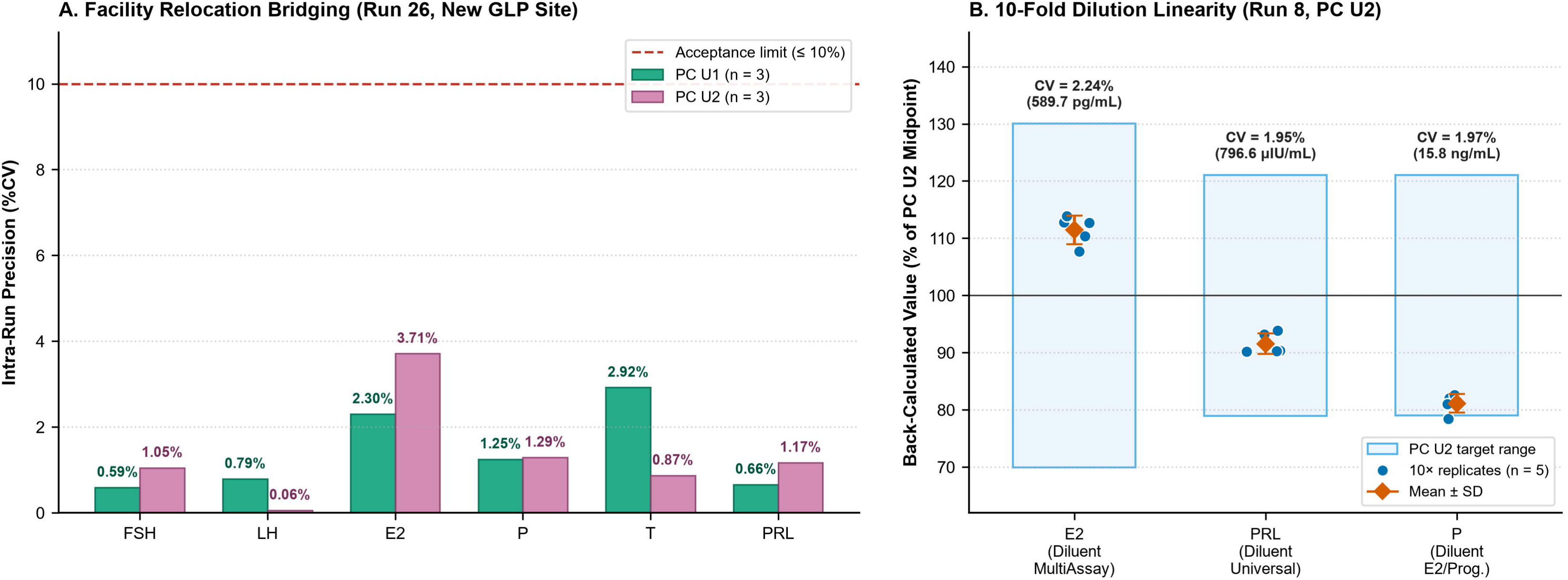
Facility relocation bridging and 10-fold dilution linearity. (A) Intra-run %CV (n = 3 replicates per QC level) for all six hormones in Run 26 following relocation of the cobas e 411 analyzer to the new GLP facility (acceptance limit ≤10%). (B) Back-calculated 10-fold dilution linearity of PC U2 (Run 8, n = 5 replicates) for E2 (Diluent MultiAssay), PRL (Diluent Universal), and P (Diluent Estradiol/Progesterone), normalized to PC U2 target midpoints (shaded blue boxes indicate lot-specific PC U2 target ranges; orange diamonds show mean ± SD).

**Table 4.** Facility relocation bridging (Run 26, n = 3/level) and 10-fold dilution linearity (Run 8, PC U2, n = 5 replicates).

| **Analyte (Unit)** | **Bridging PC U1 Mean (%CV)** | **Bridging PC U2 Mean (%CV)** | **10× Dilution Diluent** | **10× Back-Calc. Mean ± SD (%CV)** | **PC U2 Target Range** |
|---|---|---|---|---|---|
| FSH (mIU/mL) | 23.78 (0.59%) | 52.01 (1.05%) | Not required (wide AMR) | — | — |
| LH (mIU/mL) | 10.17 (0.79%) | 50.18 (0.06%) | Not required (wide AMR) | — | — |
| E2 (pg/mL) | 93.47 (2.30%) | 512.50 (3.71%) | Diluent MultiAssay | 589.74 ± 13.18 (2.24%) | 370.0–688.0 |
| P (ng/mL) | 8.11 (1.25%) | 20.00 (1.29%) | Diluent Estradiol/Progesterone | 15.82 ± 0.31 (1.97%) | 15.4–23.6 |
| T (ng/mL) | 5.83 (2.92%) | 2.40 (0.87%) | Not required (wide AMR) | — | — |
| PRL (µIU/mL) | 258.03 (0.66%) | 960.03 (1.17%) | Diluent Universal | 796.58 ± 15.50 (1.95%) | 687.0–1053.0 |

*Bridging acceptance: intra-run %CV ≤10% and 100% within Lot 75463490/75463590 target ranges. Dilution linearity acceptance: %CV ≤20% and back-calculated mean within Lot 62899990/62900190 PC U2 target range. AMR, analytical measuring range.*

In the 10-fold dilution linearity study (Run 8, PC U2, n = 5 replicates; Table 4; Fig. 3B; Supplementary Table S10), analyte-specific Roche diluents yielded highly reproducible back-calculated concentrations: E2 (Diluent MultiAssay) averaged 589.74 ± 13.18 pg/mL (%CV 2.24%, target range 370–688 pg/mL), PRL (Diluent Universal) averaged 796.58 ± 15.50 μIU/mL (%CV 1.95%, target range 687–1053 μIU/mL), and P (Diluent Estradiol/Progesterone) averaged 15.82 ± 0.31 ng/mL (%CV 1.97%, target range 15.4–23.6 ng/mL). All three analytes satisfied the ≤20% CV and target-range accuracy criteria, confirming reliable 10-fold dilution for supraphysiological or hyperprolactinemic clinical trial specimens.

### 3.4 Authentic human serum stability under dual-temperature and freeze–thaw storage

All six reproductive hormones met the pre-specified stability acceptance criterion (≥67% of individual donor sera within ±25% of baseline) across every validated ambient, frozen, and freeze–thaw-plus-storage condition (Table 5; Figs. 4 and 5; Supplementary Tables S11–S14).

**Fig. 4.**
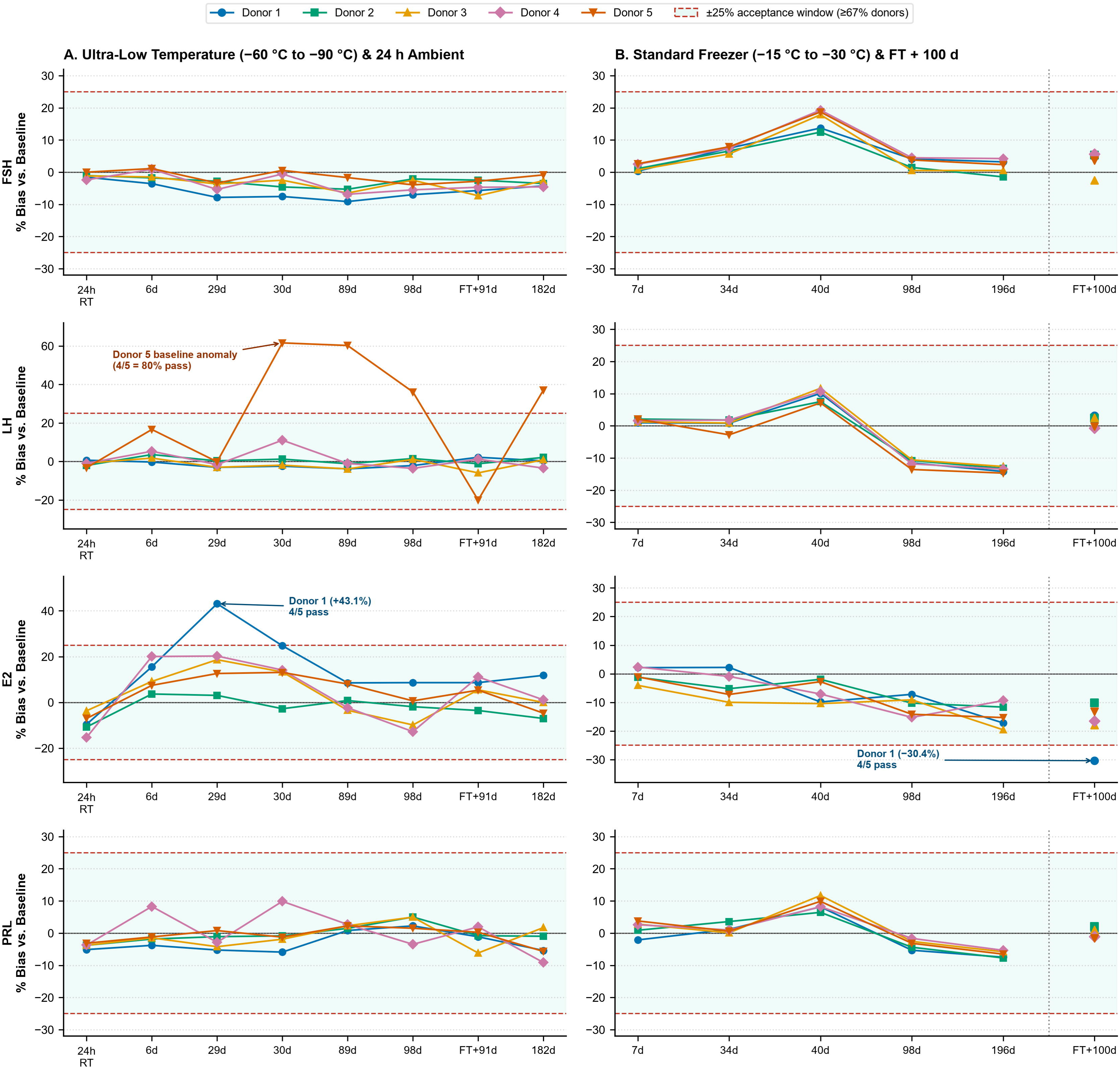
Authentic human serum stability of FSH, LH, E2, and PRL (Cohort 1, n = 5 individual donors) stored at (A) −60 °C to −90 °C (including 24 h ambient storage and 1 freeze–thaw cycle plus 91 d storage) and (B) −15 °C to −30 °C (up to 196 d, plus 1 freeze–thaw cycle followed by 100 d storage benchmarked against a dedicated baseline, separated by vertical dotted lines). Shaded green regions denote the ±25% acceptance window (criterion: ≥67% [≥4/5] donors within ±25%). Annotated outliers (Donor 5 LH baseline anomaly; Donor 1 low-baseline E2) still met the 4/5 (80%) passing criterion.

**Fig. 5.**
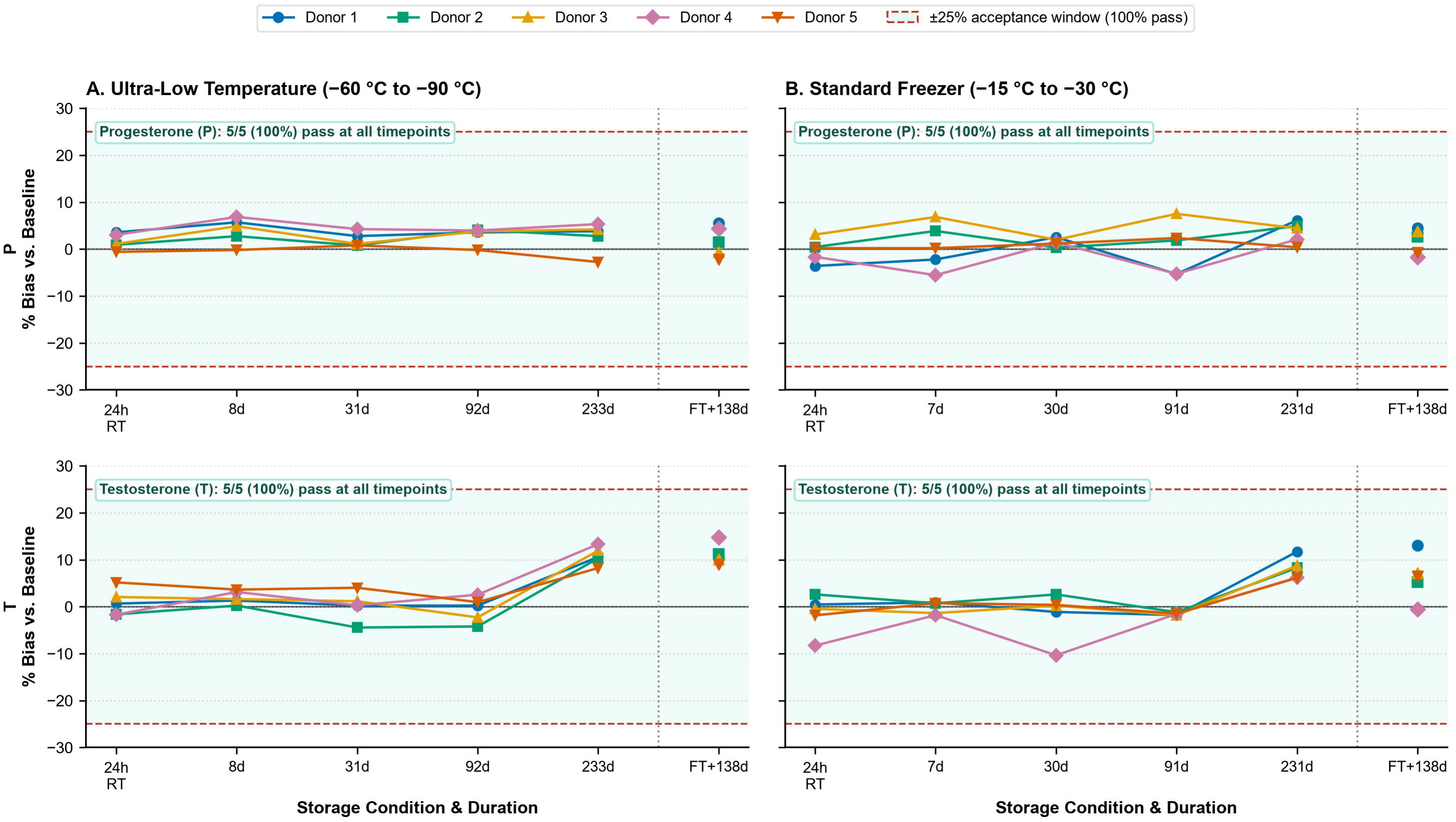
Authentic human serum stability of progesterone (P) and testosterone (T) in the re-selected quantifiable donor cohort (Cohort 2, n = 5 individual donors, Runs 21–26) stored at (A) −60 °C to −90 °C (24 h ambient, up to 233 d, and FT+138 d) and (B) −15 °C to −30 °C (24 h ambient, up to 231 d, and FT+138 d). All five donors (100%) remained within ±25% of baseline across every tested condition.

**Table 5.** Summary of validated authentic human serum stability across ambient, frozen, and freeze–thaw-plus-storage conditions (n = 5 donors/cohort).

| **Analyte** | **Ambient (10–30 °C)** | **−15 °C to −30 °C Long-Term** | **−60 °C to −90 °C Long-Term** | **1× FT + −15 to −30 °C** | **1× FT + −60 to −90 °C** | **Passing Bias Range (%)** |
|---|---|---|---|---|---|---|
| FSH | 24 h (5/5) | 196 d (5/5) | 182 d (5/5) | 100 d (5/5) | 91 d (5/5) | −9.13% to +19.28% |
| LH | 24 h (5/5) | 196 d (5/5) | 182 d (4/5*) | 100 d (5/5) | 91 d (5/5) | −20.08% to +16.60% |
| E2 | 24 h (5/5) | 196 d (5/5) | 182 d (4/5–5/5†) | 100 d (4/5†) | 91 d (5/5) | −19.60% to +24.74% |
| PRL | 24 h (5/5) | 196 d (5/5) | 182 d (5/5) | 100 d (5/5) | 91 d (5/5) | −9.14% to +13.72% |
| P | 24 h (5/5) | 231 d (5/5) | 233 d (5/5) | 138 d (5/5) | 138 d (5/5) | −5.55% to +7.51% |
| T | 24 h (5/5) | 231 d (5/5) | 233 d (5/5) | 138 d (5/5) | 138 d (5/5) | −10.36% to +14.73% |

*Acceptance criterion: ≥67% (≥4/5) donor sera within ±25% bias relative to baseline. \*Donor 5 LH at −60 to −90 °C showed a persistent positive bias (+36.10% to +61.58% from Day 30–182) attributable to an anomalously low initial baseline (5.18 vs. 7.15 mIU/mL in the paired −20 °C cohort); 4/5 (80%) donors passed at all timepoints. †Donor 1 E2 (lowest baseline, 20.09–31.39 pg/mL) had isolated excursions at Day 29 (−80 °C, +43.11%) and FT+100 d (−20 °C, −30.39%); 4/5 (80%) donors passed.*

For FSH, LH, E2, and PRL (Cohort 1, n = 5 donors; Fig. 4), 24 h ambient stability (10–30 °C) achieved 5/5 (100%) donor compliance with biases between −15.35% and +0.62%. Under ultra-low temperature storage (−60 °C to −90 °C; Fig. 4A), FSH and PRL achieved 5/5 (100%) pass rates at all timepoints through 182 days and after one freeze–thaw cycle plus 91 days frozen storage (FSH bias −9.13% to +1.13%; PRL bias −9.14% to +9.88%). E2 passed at all timepoints through 182 days and FT+91 days, with a single excursion in Donor 1 (lowest baseline, 20.09 pg/mL) at Day 29 (+43.11%; 4/5 = 80% passed; all other E2 readings −15.35% to +24.74%). For LH at −60 °C to −90 °C, Donors 1–4 remained tightly stable (−5.95% to +11.03%) through 182 days and FT+91 days (4/5 = 80% passed at every timepoint), whereas Donor 5 exhibited a persistent positive bias (+36.10% to +61.58%) from Day 30 onward. Cross-comparison with Donor 5’s paired −15 °C to −30 °C cohort (Fig. 4B) revealed that Donor 5’s baseline LH was 5.18 mIU/mL in the −60 °C to −90 °C run versus 7.15 mIU/mL in the −15 °C to −30 °C run, while subsequent concentrations at −60 °C to −90 °C (7.05–8.37 mIU/mL) closely matched the −15 °C to −30 °C baseline—indicating an anomalously low initial baseline determination rather than true LH instability.

Under standard freezer storage (−15 °C to −30 °C; Fig. 4B), all four hormones (FSH, LH, E2, PRL) demonstrated 5/5 (100%) compliance through 196 days, and ≥4/5 (80%–100%) compliance after one freeze–thaw cycle plus 100 days storage (one excursion in Donor 1 E2 at −30.39%, baseline 31.39 pg/mL; 4/5 = 80% passed). Notably, all five donors exhibited a coordinated, modest upward shift at Day 40 (Run 18: FSH +12.45% to +19.28%, LH +4.76% to +11.67%, PRL +6.45% to +13.72%) followed by a coordinated downward shift for LH at Days 98 and 196 (Runs 20 and 25: −10.58% to −14.69%), directly mirroring the ∼12% LH QC midpoint shift documented in Runs 20 and 25 (Fig. 2B).

For P and T, initial unscreened donor sera contained endogenous concentrations below the LLOQ for several individuals, causing non-reportable stability failures in early runs. Upon re-selecting five human donors with quantifiable endogenous P (4.52–14.16 ng/mL) and T (3.53–5.38 ng/mL) (Cohort 2, Runs 21–26; Fig. 5), both steroid hormones achieved 5/5 (100%) donor compliance at every single condition: 24 h ambient (P −3.60% to +3.56%; T −8.29% to +5.16%), up to 233 days at −60 °C to −90 °C (P −2.76% to +6.85%; T −4.45% to +13.31%), up to 231 days at −15 °C to −30 °C (P −5.55% to +7.51%; T −10.36% to +11.71%), and one freeze–thaw cycle followed by 138 days storage at both −60 °C to −90 °C (P −2.17% to +5.54%; T +8.99% to +14.73%) and −15 °C to −30 °C (P −1.66% to +4.50%; T −0.52% to +13.06%). The slight uniform +6% to +14% elevation in T at Days 231/233 and FT+138 days (Run 26) directly paralleled the post-relocation T reagent-lot shift observed in Run 26 QC (Fig. 2E).

## 4. Discussion

Deploying commercial IVD immunoassays as regulated clinical trial biomarker endpoints requires bridging two distinct quality cultures: clinical laboratory accreditation standards (CAP LAP All Common/Chemistry Checklists and CLSI EP15/EP06) and GLP/GCLP bioanalytical method validation [11–17]. In this 19-month validation study, we demonstrated that the six-analyte Roche Elecsys reproductive hormone panel on the cobas e 411 analyzer satisfies both frameworks, achieving robust multi-analyst precision (inter-assay %CV 1.18%–4.98%), 100% QC compliance across 572 longitudinal determinations, verified post-relocation continuity, accurate 10-fold dilution linearity, and extended authentic human serum stability up to 182–233 days at both −15 °C to −30 °C and −60 °C to −90 °C.

Our 5-day precision performance compares favorably with published clinical evaluations of second- and third-generation Elecsys reproductive hormone assays [5–7]. Five analytes (FSH, LH, P, T, and PRL) exhibited inter-assay %CVs ≤2.20%, while E2 showed slightly higher dispersion (2.88% at PC U1 and 4.98% at PC U2), consistent with the steeper signal-to-concentration slope of competitive small-molecule steroid immunoassays [2,5]. Importantly, 10-fold dilution of PC U2 with analyte-specific Roche diluents yielded %CVs of 1.95%–2.24% and accurate back-calculated means for E2, P, and PRL, fulfilling CAP analytical measurement range / reportable dilution verification expectations [16,17]. Note that for P, the 10-fold back-calculated mean (15.82 ng/mL) sat near the lower edge of the Lot 62899990/62900190 PC U2 target window (15.4–23.6 ng/mL; 81.1% of midpoint), suggesting that routine clinical trial samples should be diluted only when concentrations exceed the 60.0 ng/mL upper measuring limit and that diluent lot verification remains prudent.

A major practical contribution of this dataset is the dual-temperature, multi-month authentic human serum stability characterization paired with freeze–thaw-plus-storage verification. Previous investigations of serum sex hormone stability have documented general robustness of gonadotropins and steroids at −20 °C and −80 °C, but often relied on pooled sera, lacked simultaneous −20 °C versus −80 °C comparisons on the same automated platform, or omitted post-freeze–thaw prolonged storage [18–20]. Our finding that all six hormones remain stable for 24 h at ambient temperature (10–30 °C), for 6–7.5 months at both standard freezer (−15 °C to −30 °C) and ultra-low (−60 °C to −90 °C) temperatures, and for 91–138 days after an intervening freeze–thaw cycle provides direct operational flexibility for multi-center clinical trials where biospecimens are stored at −20 °C at clinical sites, shipped on dry ice, thawed for primary analysis, and re-frozen at −80 °C for secondary testing or incurred sample reanalysis.

Three operational lessons from this 19-month study merit emphasis for clinical central laboratories and bioanalytical facilities operating under dual GLP and CAP-aligned systems. First, pre-screening donor sera for endogenous analyte concentrations well above the LLOQ is indispensable before launching long-term P and T stability studies. Because basal P in men or follicular-phase women and basal T in women frequently approach or fall below assay LLOQs [2,21], unscreened donor panels risk avoidable stability failures; our re-selected quantifiable cohort cleanly demonstrated 100% (5/5) stability through 231–233 days. Second, integrating CAP-style longitudinal Levey–Jennings QC and reagent-lot monitoring [17,22,23] with stability interpretation prevents misattributing inter-lot calibration shifts to specimen degradation. Both the synchronized Day 98–196 downward shift in LH (−11% to −15%) and the Day 231–233 upward shift in T (+6% to +14%) tracked the exact magnitude and direction of concurrent QC lot/reagent shifts on the cobas e 411, confirming chemical stability of the stored sera. Third, a single-run triplicate bridging protocol across both QC levels (Run 26) provided an efficient, audit-ready fulfillment of CAP post-relocation re-verification (COM.40000) and GLP facility-transfer expectations [17].

Several limitations should be transparently acknowledged. First, because this study verified commercial CE-marked/NMPA-registered IVD kits rather than developing de novo assays, interference testing (hemolysis, lipemia, icterus, heterophilic antibodies, and biotin) and method comparison against isotope-dilution liquid chromatography–tandem mass spectrometry (ID-LC-MS/MS) were not repeated; laboratories supporting clinical trials in populations with very low steroid concentrations (e.g., postmenopausal women on aromatase inhibitors or pediatric cohorts) should recognize known low-end immunoassay cross-reactivity limitations and consider LC-MS/MS confirmation where clinically required [2,21]. Second, precision, accuracy, and dilution linearity relied on manufacturer lyophilized serum controls (PreciControl Universal) rather than native clinical serum pools, and stability was evaluated in five donors with single determinations per timepoint (consistent with the validated protocol, though duplicate baseline measurements would mitigate isolated baseline anomalies such as Donor 5 LH). Third, only one freeze–thaw cycle followed by prolonged storage was evaluated; additional freeze–thaw cycles should be validated if clinical workflows require repeated sample re-access.

## 5. Conclusions

Automated Elecsys ECLIA methods for human serum FSH, LH, E2, P, T, and PRL on the Roche cobas e 411 analyzer demonstrated high 5-day multi-analyst precision (inter-assay %CV 1.18%–4.98%), 100% longitudinal QC compliance over 19 months (572/572 determinations across three QC lots), CAP-aligned facility relocation continuity, accurate 10-fold dilution linearity for E2, P, and PRL, and extended authentic human serum stability at ambient temperature (24 h), −15 °C to −30 °C (196–231 d), −60 °C to −90 °C (182–233 d), and post-freeze–thaw storage (91–138 d). This GLP- and CAP-aligned validation package establishes a practical, audit-ready benchmark for deploying automated reproductive hormone panels in global clinical trials.

## CRediT authorship contribution statement

Ying Wang: Conceptualization, Methodology, Investigation, Data curation, Formal analysis, Writing – original draft; Feilin Wu: Conceptualization, Methodology, Investigation, Data curation, Formal analysis, Writing – original draft; Wuyu Li: Investigation, Validation; Hongjuan Wang: Quality assurance, Supervision, Validation; Kaitong Li: Conceptualization, Supervision, Project administration, Resources, Writing – review & editing.

## Ethical statement

This method validation utilized anonymized blank human serum specimens without prospective clinical intervention, patient recruitment, or access to personally identifiable donor information (Clinical Trial Ethics Committee of Zibo Wanjie Cancer Hospital (approval No. 2023-03-26-K01, dated 26 July 2023)). All laboratory procedures complied with FDA 21 CFR Part 58, China NMPA GLP (Order No. 34), and CFDI/NMPA 2025 clinical trial bioanalytical laboratory management guidelines.

## Data availability

All summary validation data and complete run-by-run datasets are provided in the main manuscript and Supplementary Tables S1–S14. Additional instrument printouts are archived at JOINN (Beijing) Testing Technology Co., Ltd. under GLP SOPs and are available from the corresponding author upon reasonable request.

## Acknowledgments

The authors thank Dandan Jia and Zhuo Wang of the Quality Assurance Unit (QAU), JOINN (Beijing) Testing Technology Co., Ltd., for independent GLP protocol, raw data, and final report audits.

