## Supplementary Tables S1-S14 for "GLP- and CAP-aligned validation and 19-month longitudinal performance of automated electrochemiluminescence immunoassays for six human serum reproductive hormones (FSH, LH, estradiol, progesterone, testosterone, and prolactin)"

**Table S1. Longitudinal bracketing QC data for human serum FSH (22 valid runs, 44 pairs).**

| **Run** | **Date** | **QC Lot** | **PC U1 (mIU/mL)** | **U1 % Mid** | **PC U2 (mIU/mL)** | **U2 % Mid** | **Status** |
| --- | --- | --- | --- | --- | --- | --- | --- |
| RUN 1 | 2023.11.23 | 66159090/66159290 | 25.67 | 103.5% | 50.82 | 105.2% | Pass |
| RUN 1 | 2023.11.23 | 66159090/66159290 | 26.74 | 107.8% | 52.38 | 108.5% | Pass |
| RUN 2 | 2023.11.24 | 66159090/66159290 | 26.25 | 105.8% | 50.86 | 105.3% | Pass |
| RUN 2 | 2023.11.24 | 66159090/66159290 | 26.99 | 108.8% | 51.34 | 106.3% | Pass |
| RUN 3 | 2023.11.27 | 62899990/62900190 | 25.55 | 103.0% | 53.07 | 102.5% | Pass |
| RUN 3 | 2023.11.27 | 62899990/62900190 | 26.12 | 105.3% | 55.14 | 106.5% | Pass |
| RUN 4 | 2023.11.28 | 62899990/62900190 | 25.79 | 104.0% | 54.24 | 104.7% | Pass |
| RUN 4 | 2023.11.28 | 62899990/62900190 | 25.82 | 104.1% | 54.79 | 105.8% | Pass |
| RUN 5 | 2023.11.29 | 62899990/62900190 | 25.36 | 102.3% | 53.38 | 103.0% | Pass |
| RUN 5 | 2023.11.29 | 62899990/62900190 | 25.6 | 103.2% | 53.71 | 103.7% | Pass |
| RUN 6 | 2023.11.29 | 62899990/62900190 | 26.59 | 107.2% | 55.79 | 107.7% | Pass |
| RUN 6 | 2023.11.29 | 62899990/62900190 | 26.79 | 108.0% | 57.27 | 110.6% | Pass |
| RUN 7 | 2023.12.04 | 62899990/62900190 | 25.69 | 103.6% | 54.43 | 105.1% | Pass |
| RUN 7 | 2023.12.04 | 62899990/62900190 | 26.61 | 107.3% | 56.33 | 108.8% | Pass |
| RUN 9 | 2023.12.27 | 66159090/66159290 | 24.94 | 100.6% | 49.9 | 103.3% | Pass |
| RUN 9 | 2023.12.27 | 66159090/66159290 | 25.71 | 103.7% | 50.14 | 103.8% | Pass |
| RUN 10 | 2023.12.28 | 66159090/66159290 | 25.09 | 101.2% | 49.79 | 103.1% | Pass |
| RUN 10 | 2023.12.28 | 66159090/66159290 | 27.29 | 110.0% | 50.45 | 104.5% | Pass |
| RUN 11 | 2024.02.26 | 66159090/66159290 | 24.0 | 96.8% | 47.58 | 98.5% | Pass |
| RUN 11 | 2024.02.26 | 66159090/66159290 | 24.77 | 99.9% | 48.14 | 99.7% | Pass |
| RUN 12 | 2024.03.05 | 66159090/66159290 | 25.06 | 101.0% | 49.24 | 102.0% | Pass |
| RUN 12 | 2024.03.05 | 66159090/66159290 | 25.2 | 101.6% | 48.39 | 100.2% | Pass |
| RUN 13 | 2024.03.06 | 66159090/66159290 | 24.97 | 100.7% | 49.81 | 103.1% | Pass |
| RUN 13 | 2024.03.06 | 66159090/66159290 | 24.64 | 99.3% | 48.71 | 100.8% | Pass |
| RUN 14 | 2024.03.14 | 66159090/66159290 | 25.1 | 101.2% | 48.51 | 100.4% | Pass |
| RUN 14 | 2024.03.14 | 66159090/66159290 | 25.16 | 101.5% | 48.69 | 100.8% | Pass |
| RUN 15 | 2024.03.27 | 66159090/66159290 | 25.6 | 103.2% | 50.44 | 104.4% | Pass |
| RUN 15 | 2024.03.27 | 66159090/66159290 | 25.36 | 102.3% | 50.98 | 105.5% | Pass |
| RUN 16 | 2024.04.10 | 66159090/66159290 | 25.92 | 104.5% | 51.8 | 107.2% | Pass |
| RUN 16 | 2024.04.10 | 66159090/66159290 | 27.59 | 111.2% | 54.08 | 112.0% | Pass |
| RUN 18 | 2024.04.16 | 66159090/66159290 | 26.41 | 106.5% | 52.62 | 108.9% | Pass |
| RUN 18 | 2024.04.16 | 66159090/66159290 | 26.35 | 106.2% | 51.98 | 107.6% | Pass |
| RUN 19 | 2024.05.28 | 66159090/66159290 | 25.17 | 101.5% | 49.25 | 102.0% | Pass |
| RUN 19 | 2024.05.28 | 66159090/66159290 | 25.57 | 103.1% | 51.3 | 106.2% | Pass |
| RUN 20 | 2024.06.13 | 66159090/66159290 | 25.59 | 103.2% | 50.56 | 104.7% | Pass |
| RUN 20 | 2024.06.13 | 66159090/66159290 | 25.51 | 102.9% | 49.88 | 103.3% | Pass |
| RUN 25 | 2024.09.18 | 66159090/66159290 | 25.05 | 101.0% | 49.45 | 102.4% | Pass |
| RUN 25 | 2024.09.18 | 66159090/66159290 | 25.61 | 103.3% | 51.8 | 107.2% | Pass |
| RUN 26 | 2025.02.06 | 75463490/75463590 | 23.67 | 104.7% | 50.84 | 102.5% | Pass |
| RUN 26 | 2025.02.06 | 75463490/75463590 | 23.81 | 105.3% | 51.1 | 103.0% | Pass |
| RUN 27 | 2025.02.08 | 75463490/75463590 | 22.67 | 100.3% | 49.61 | 100.0% | Pass |
| RUN 27 | 2025.02.08 | 75463490/75463590 | 22.46 | 99.4% | 48.68 | 98.2% | Pass |
| RUN 28 | 2025.06.13 | 75463490/75463590 | 23.73 | 105.0% | 51.41 | 103.7% | Pass |
| RUN 28 | 2025.06.13 | 75463490/75463590 | 23.58 | 104.3% | 50.77 | 102.4% | Pass |

*All 88 determinations fell within lot-specific manufacturer target ranges.*

**Table S2. Longitudinal bracketing QC data for human serum LH (22 valid runs, 44 pairs).**

| **Run** | **Date** | **QC Lot** | **PC U1 (mIU/mL)** | **U1 % Mid** | **PC U2 (mIU/mL)** | **U2 % Mid** | **Status** |
| --- | --- | --- | --- | --- | --- | --- | --- |
| RUN 1 | 2023.11.23 | 66159090/66159290 | 11.15 | 99.3% | 48.44 | 97.7% | Pass |
| RUN 1 | 2023.11.23 | 66159090/66159290 | 11.32 | 100.8% | 49.0 | 98.8% | Pass |
| RUN 2 | 2023.11.24 | 66159090/66159290 | 11.11 | 99.0% | 48.92 | 98.6% | Pass |
| RUN 2 | 2023.11.24 | 66159090/66159290 | 11.54 | 102.8% | 49.85 | 100.5% | Pass |
| RUN 3 | 2023.11.27 | 62899990/62900190 | 10.36 | 97.9% | 47.48 | 93.3% | Pass |
| RUN 3 | 2023.11.27 | 62899990/62900190 | 10.5 | 99.2% | 48.88 | 96.0% | Pass |
| RUN 4 | 2023.11.28 | 62899990/62900190 | 10.33 | 97.6% | 48.45 | 95.2% | Pass |
| RUN 4 | 2023.11.28 | 62899990/62900190 | 10.4 | 98.2% | 49.51 | 97.3% | Pass |
| RUN 5 | 2023.11.29 | 62899990/62900190 | 10.51 | 99.3% | 49.87 | 98.0% | Pass |
| RUN 5 | 2023.11.29 | 62899990/62900190 | 10.51 | 99.3% | 49.85 | 97.9% | Pass |
| RUN 6 | 2023.11.29 | 62899990/62900190 | 10.56 | 99.8% | 49.84 | 97.9% | Pass |
| RUN 6 | 2023.11.29 | 62899990/62900190 | 11.08 | 104.7% | 50.94 | 100.1% | Pass |
| RUN 7 | 2023.12.04 | 62899990/62900190 | 10.77 | 101.8% | 50.22 | 98.7% | Pass |
| RUN 7 | 2023.12.04 | 62899990/62900190 | 10.82 | 102.2% | 51.07 | 100.3% | Pass |
| RUN 9 | 2023.12.27 | 66159090/66159290 | 11.11 | 99.0% | 48.12 | 97.0% | Pass |
| RUN 9 | 2023.12.27 | 66159090/66159290 | 11.42 | 101.7% | 50.57 | 102.0% | Pass |
| RUN 10 | 2023.12.28 | 66159090/66159290 | 11.14 | 99.2% | 49.23 | 99.2% | Pass |
| RUN 10 | 2023.12.28 | 66159090/66159290 | 11.51 | 102.5% | 50.94 | 102.7% | Pass |
| RUN 11 | 2024.02.26 | 66159090/66159290 | 10.61 | 94.5% | 46.17 | 93.1% | Pass |
| RUN 11 | 2024.02.26 | 66159090/66159290 | 10.88 | 96.9% | 47.34 | 95.4% | Pass |
| RUN 12 | 2024.03.05 | 66159090/66159290 | 11.05 | 98.4% | 48.13 | 97.0% | Pass |
| RUN 12 | 2024.03.05 | 66159090/66159290 | 11.01 | 98.1% | 48.76 | 98.3% | Pass |
| RUN 13 | 2024.03.06 | 66159090/66159290 | 10.92 | 97.3% | 49.0 | 98.8% | Pass |
| RUN 13 | 2024.03.06 | 66159090/66159290 | 11.0 | 98.0% | 48.92 | 98.6% | Pass |
| RUN 14 | 2024.03.14 | 66159090/66159290 | 10.96 | 97.6% | 47.41 | 95.6% | Pass |
| RUN 14 | 2024.03.14 | 66159090/66159290 | 11.11 | 99.0% | 49.93 | 100.7% | Pass |
| RUN 15 | 2024.03.27 | 66159090/66159290 | 11.19 | 99.7% | 49.97 | 100.8% | Pass |
| RUN 15 | 2024.03.27 | 66159090/66159290 | 11.42 | 101.7% | 50.01 | 100.8% | Pass |
| RUN 16 | 2024.04.10 | 66159090/66159290 | 10.79 | 96.1% | 47.37 | 95.5% | Pass |
| RUN 16 | 2024.04.10 | 66159090/66159290 | 11.09 | 98.8% | 48.52 | 97.8% | Pass |
| RUN 18 | 2024.04.16 | 66159090/66159290 | 11.01 | 98.1% | 47.64 | 96.0% | Pass |
| RUN 18 | 2024.04.16 | 66159090/66159290 | 11.0 | 98.0% | 48.39 | 97.6% | Pass |
| RUN 19 | 2024.05.28 | 66159090/66159290 | 10.89 | 97.0% | 49.26 | 99.3% | Pass |
| RUN 19 | 2024.05.28 | 66159090/66159290 | 11.34 | 101.0% | 48.98 | 98.8% | Pass |
| RUN 20 | 2024.06.13 | 66159090/66159290 | 9.77 | 87.0% | 42.41 | 85.5% | Pass |
| RUN 20 | 2024.06.13 | 66159090/66159290 | 9.67 | 86.2% | 42.79 | 86.3% | Pass |
| RUN 25 | 2024.09.18 | 66159090/66159290 | 9.61 | 85.6% | 41.87 | 84.4% | Pass |
| RUN 25 | 2024.09.18 | 66159090/66159290 | 9.87 | 87.9% | 42.31 | 85.3% | Pass |
| RUN 26 | 2025.02.06 | 75463490/75463590 | 9.88 | 102.2% | 47.68 | 98.1% | Pass |
| RUN 26 | 2025.02.06 | 75463490/75463590 | 9.85 | 101.9% | 48.8 | 100.4% | Pass |
| RUN 27 | 2025.02.08 | 75463490/75463590 | 9.78 | 101.1% | 49.05 | 100.9% | Pass |
| RUN 27 | 2025.02.08 | 75463490/75463590 | 10.0 | 103.4% | 48.11 | 99.0% | Pass |
| RUN 28 | 2025.06.13 | 75463490/75463590 | 10.13 | 104.8% | 49.74 | 102.3% | Pass |
| RUN 28 | 2025.06.13 | 75463490/75463590 | 10.17 | 105.2% | 50.34 | 103.6% | Pass |

*All 88 determinations fell within lot-specific manufacturer target ranges.*

**Table S3. Longitudinal bracketing QC data for human serum E2 (23 valid runs, 46 pairs).**

| **Run** | **Date** | **QC Lot** | **PC U1 (pg/mL)** | **U1 % Mid** | **PC U2 (pg/mL)** | **U2 % Mid** | **Status** |
| --- | --- | --- | --- | --- | --- | --- | --- |
| RUN 1 | 2023.11.23 | 66159090/66159290 | 86.84 | 95.0% | 488.4 | 99.3% | Pass |
| RUN 1 | 2023.11.23 | 66159090/66159290 | 90.58 | 99.0% | 480.8 | 97.7% | Pass |
| RUN 2 | 2023.11.24 | 66159090/66159290 | 91.7 | 100.3% | 495.4 | 100.7% | Pass |
| RUN 2 | 2023.11.24 | 66159090/66159290 | 93.19 | 101.9% | 497.1 | 101.0% | Pass |
| RUN 3 | 2023.11.27 | 62899990/62900190 | 91.52 | 94.5% | 452.6 | 85.6% | Pass |
| RUN 3 | 2023.11.27 | 62899990/62900190 | 96.66 | 99.8% | 473.7 | 89.5% | Pass |
| RUN 4 | 2023.11.28 | 62899990/62900190 | 93.67 | 96.7% | 503.5 | 95.2% | Pass |
| RUN 4 | 2023.11.28 | 62899990/62900190 | 89.7 | 92.6% | 437.0 | 82.6% | Pass |
| RUN 5 | 2023.11.29 | 62899990/62900190 | 88.33 | 91.2% | 434.7 | 82.2% | Pass |
| RUN 5 | 2023.11.29 | 62899990/62900190 | 90.11 | 93.0% | 482.3 | 91.2% | Pass |
| RUN 6 | 2023.11.29 | 62899990/62900190 | 94.32 | 97.3% | 513.7 | 97.1% | Pass |
| RUN 6 | 2023.11.29 | 62899990/62900190 | 96.53 | 99.6% | 521.8 | 98.6% | Pass |
| RUN 7 | 2023.12.04 | 62899990/62900190 | 88.38 | 91.2% | 515.7 | 97.5% | Pass |
| RUN 7 | 2023.12.04 | 62899990/62900190 | 94.3 | 97.3% | 508.7 | 96.2% | Pass |
| RUN 8 | 2023.12.15 | 62899990/62900190 | 100.4 | 103.6% | 479.5 | 90.6% | Pass |
| RUN 8 | 2023.12.15 | 62899990/62900190 | 93.37 | 96.4% | 448.6 | 84.8% | Pass |
| RUN 9 | 2023.12.27 | 66159090/66159290 | 96.55 | 105.6% | 490.7 | 99.7% | Pass |
| RUN 9 | 2023.12.27 | 66159090/66159290 | 94.65 | 103.5% | 475.1 | 96.6% | Pass |
| RUN 10 | 2023.12.28 | 66159090/66159290 | 89.14 | 97.5% | 477.8 | 97.1% | Pass |
| RUN 10 | 2023.12.28 | 66159090/66159290 | 93.35 | 102.1% | 500.0 | 101.6% | Pass |
| RUN 11 | 2024.02.26 | 66159090/66159290 | 84.44 | 92.3% | 396.4 | 80.6% | Pass |
| RUN 11 | 2024.02.26 | 66159090/66159290 | 89.86 | 98.3% | 469.8 | 95.5% | Pass |
| RUN 12 | 2024.03.05 | 66159090/66159290 | 91.27 | 99.8% | 485.6 | 98.7% | Pass |
| RUN 12 | 2024.03.05 | 66159090/66159290 | 88.22 | 96.5% | 479.8 | 97.5% | Pass |
| RUN 13 | 2024.03.06 | 66159090/66159290 | 96.8 | 105.8% | 500.7 | 101.8% | Pass |
| RUN 13 | 2024.03.06 | 66159090/66159290 | 92.34 | 101.0% | 464.2 | 94.3% | Pass |
| RUN 14 | 2024.03.14 | 66159090/66159290 | 92.83 | 101.5% | 417.8 | 84.9% | Pass |
| RUN 14 | 2024.03.14 | 66159090/66159290 | 95.42 | 104.3% | 486.4 | 98.9% | Pass |
| RUN 15 | 2024.03.27 | 66159090/66159290 | 91.95 | 100.5% | 486.8 | 98.9% | Pass |
| RUN 15 | 2024.03.27 | 66159090/66159290 | 84.31 | 92.2% | 465.8 | 94.7% | Pass |
| RUN 16 | 2024.04.10 | 66159090/66159290 | 92.01 | 100.6% | 446.5 | 90.8% | Pass |
| RUN 16 | 2024.04.10 | 66159090/66159290 | 92.33 | 101.0% | 501.4 | 101.9% | Pass |
| RUN 18 | 2024.04.16 | 66159090/66159290 | 90.84 | 99.3% | 483.5 | 98.3% | Pass |
| RUN 18 | 2024.04.16 | 66159090/66159290 | 90.82 | 99.3% | 501.6 | 102.0% | Pass |
| RUN 19 | 2024.05.28 | 66159090/66159290 | 88.35 | 96.6% | 458.4 | 93.2% | Pass |
| RUN 19 | 2024.05.28 | 66159090/66159290 | 82.69 | 90.4% | 431.1 | 87.6% | Pass |
| RUN 20 | 2024.06.13 | 66159090/66159290 | 88.75 | 97.0% | 470.2 | 95.6% | Pass |
| RUN 20 | 2024.06.13 | 66159090/66159290 | 93.22 | 101.9% | 470.6 | 95.7% | Pass |
| RUN 25 | 2024.09.18 | 66159090/66159290 | 89.5 | 97.9% | 426.1 | 86.6% | Pass |
| RUN 25 | 2024.09.18 | 66159090/66159290 | 87.23 | 95.4% | 459.4 | 93.4% | Pass |
| RUN 26 | 2025.02.06 | 75463490/75463590 | 93.96 | 100.0% | 527.9 | 97.8% | Pass |
| RUN 26 | 2025.02.06 | 75463490/75463590 | 92.6 | 98.6% | 516.5 | 95.7% | Pass |
| RUN 27 | 2025.02.08 | 75463490/75463590 | 103.3 | 110.0% | 511.6 | 94.7% | Pass |
| RUN 27 | 2025.02.08 | 75463490/75463590 | 102.0 | 108.6% | 521.0 | 96.5% | Pass |
| RUN 28 | 2025.06.13 | 75463490/75463590 | 93.37 | 99.4% | 518.8 | 96.1% | Pass |
| RUN 28 | 2025.06.13 | 75463490/75463590 | 87.05 | 92.7% | 511.8 | 94.8% | Pass |

*All 92 determinations fell within lot-specific manufacturer target ranges.*

**Table S4. Longitudinal bracketing QC data for human serum P (27 valid runs, 54 pairs).**

| **Run** | **Date** | **QC Lot** | **PC U1 (ng/mL)** | **U1 % Mid** | **PC U2 (ng/mL)** | **U2 % Mid** | **Status** |
| --- | --- | --- | --- | --- | --- | --- | --- |
| RUN 1 | 2023.11.23 | 66159090/66159290 | 7.19 | 92.2% | 18.44 | 94.1% | Pass |
| RUN 1 | 2023.11.23 | 66159090/66159290 | 7.14 | 91.5% | 18.78 | 95.8% | Pass |
| RUN 2 | 2023.11.24 | 66159090/66159290 | 7.36 | 94.4% | 18.53 | 94.5% | Pass |
| RUN 2 | 2023.11.24 | 66159090/66159290 | 7.46 | 95.6% | 18.81 | 96.0% | Pass |
| RUN 3 | 2023.11.27 | 62899990/62900190 | 7.29 | 93.2% | 17.83 | 91.4% | Pass |
| RUN 3 | 2023.11.27 | 62899990/62900190 | 7.27 | 93.0% | 18.72 | 96.0% | Pass |
| RUN 4 | 2023.11.28 | 62899990/62900190 | 7.36 | 94.1% | 18.27 | 93.7% | Pass |
| RUN 4 | 2023.11.28 | 62899990/62900190 | 7.24 | 92.6% | 18.0 | 92.3% | Pass |
| RUN 5 | 2023.11.29 | 62899990/62900190 | 7.29 | 93.2% | 18.2 | 93.3% | Pass |
| RUN 5 | 2023.11.29 | 62899990/62900190 | 7.29 | 93.2% | 18.37 | 94.2% | Pass |
| RUN 6 | 2023.11.29 | 62899990/62900190 | 7.22 | 92.3% | 18.27 | 93.7% | Pass |
| RUN 6 | 2023.11.29 | 62899990/62900190 | 7.39 | 94.5% | 18.93 | 97.1% | Pass |
| RUN 7 | 2023.12.04 | 62899990/62900190 | 7.45 | 95.3% | 18.75 | 96.2% | Pass |
| RUN 7 | 2023.12.04 | 62899990/62900190 | 7.49 | 95.8% | 18.51 | 94.9% | Pass |
| RUN 8 | 2023.12.15 | 62899990/62900190 | 7.72 | 98.7% | 19.31 | 99.0% | Pass |
| RUN 8 | 2023.12.15 | 62899990/62900190 | 7.74 | 99.0% | 19.01 | 97.5% | Pass |
| RUN 9 | 2023.12.27 | 66159090/66159290 | 7.68 | 98.5% | 19.43 | 99.1% | Pass |
| RUN 9 | 2023.12.27 | 66159090/66159290 | 7.71 | 98.8% | 19.37 | 98.8% | Pass |
| RUN 10 | 2023.12.28 | 66159090/66159290 | 7.43 | 95.3% | 19.02 | 97.0% | Pass |
| RUN 10 | 2023.12.28 | 66159090/66159290 | 7.55 | 96.8% | 19.37 | 98.8% | Pass |
| RUN 11 | 2024.02.26 | 66159090/66159290 | 7.97 | 102.2% | 20.06 | 102.3% | Pass |
| RUN 11 | 2024.02.26 | 66159090/66159290 | 8.32 | 106.7% | 20.24 | 103.3% | Pass |
| RUN 12 | 2024.03.05 | 66159090/66159290 | 7.49 | 96.0% | 18.99 | 96.9% | Pass |
| RUN 12 | 2024.03.05 | 66159090/66159290 | 7.44 | 95.4% | 18.84 | 96.1% | Pass |
| RUN 13 | 2024.03.06 | 66159090/66159290 | 7.44 | 95.4% | 18.94 | 96.6% | Pass |
| RUN 13 | 2024.03.06 | 66159090/66159290 | 7.53 | 96.5% | 18.86 | 96.2% | Pass |
| RUN 14 | 2024.03.14 | 66159090/66159290 | 7.36 | 94.4% | 18.34 | 93.6% | Pass |
| RUN 14 | 2024.03.14 | 66159090/66159290 | 7.24 | 92.8% | 18.86 | 96.2% | Pass |
| RUN 15 | 2024.03.27 | 66159090/66159290 | 7.53 | 96.5% | 19.01 | 97.0% | Pass |
| RUN 15 | 2024.03.27 | 66159090/66159290 | 7.3 | 93.6% | 18.76 | 95.7% | Pass |
| RUN 16 | 2024.04.10 | 66159090/66159290 | 7.61 | 97.6% | 18.98 | 96.8% | Pass |
| RUN 16 | 2024.04.10 | 66159090/66159290 | 8.01 | 102.7% | 20.14 | 102.8% | Pass |
| RUN 18 | 2024.04.16 | 66159090/66159290 | 7.34 | 94.1% | 18.69 | 95.4% | Pass |
| RUN 18 | 2024.04.16 | 66159090/66159290 | 7.83 | 100.4% | 19.16 | 97.8% | Pass |
| RUN 19 | 2024.05.28 | 66159090/66159290 | 7.48 | 95.9% | 19.4 | 99.0% | Pass |
| RUN 19 | 2024.05.28 | 66159090/66159290 | 7.5 | 96.2% | 18.85 | 96.2% | Pass |
| RUN 20 | 2024.06.13 | 66159090/66159290 | 7.18 | 92.0% | 18.38 | 93.8% | Pass |
| RUN 20 | 2024.06.13 | 66159090/66159290 | 7.27 | 93.2% | 18.26 | 93.2% | Pass |
| RUN 21 | 2024.06.18 | 66159090/66159290 | 7.55 | 96.8% | 19.57 | 99.8% | Pass |
| RUN 21 | 2024.06.18 | 66159090/66159290 | 7.34 | 94.1% | 18.27 | 93.2% | Pass |
| RUN 22 | 2024.06.19 | 66159090/66159290 | 7.44 | 95.4% | 18.88 | 96.3% | Pass |
| RUN 22 | 2024.06.19 | 66159090/66159290 | 7.36 | 94.4% | 19.06 | 97.2% | Pass |
| RUN 23 | 2024.06.26 | 66159090/66159290 | 7.31 | 93.7% | 18.86 | 96.2% | Pass |
| RUN 23 | 2024.06.26 | 66159090/66159290 | 7.58 | 97.2% | 18.77 | 95.8% | Pass |
| RUN 24 | 2024.07.19 | 66159090/66159290 | 7.31 | 93.7% | 18.84 | 96.1% | Pass |
| RUN 24 | 2024.07.19 | 66159090/66159290 | 7.54 | 96.7% | 18.34 | 93.6% | Pass |
| RUN 25 | 2024.09.18 | 66159090/66159290 | 7.42 | 95.1% | 18.87 | 96.3% | Pass |
| RUN 25 | 2024.09.18 | 66159090/66159290 | 7.46 | 95.6% | 18.61 | 95.0% | Pass |
| RUN 26 | 2025.02.06 | 75463490/75463590 | 8.08 | 98.5% | 19.93 | 98.7% | Pass |
| RUN 26 | 2025.02.06 | 75463490/75463590 | 8.41 | 102.6% | 20.15 | 99.8% | Pass |
| RUN 27 | 2025.02.08 | 75463490/75463590 | 8.53 | 104.0% | 20.26 | 100.3% | Pass |
| RUN 27 | 2025.02.08 | 75463490/75463590 | 8.28 | 101.0% | 20.49 | 101.4% | Pass |
| RUN 28 | 2025.06.13 | 75463490/75463590 | 7.92 | 96.6% | 19.53 | 96.7% | Pass |
| RUN 28 | 2025.06.13 | 75463490/75463590 | 7.88 | 96.1% | 20.05 | 99.3% | Pass |

*All 108 determinations fell within lot-specific manufacturer target ranges.*

**Table S5. Longitudinal bracketing QC data for human serum T (26 valid runs, 52 pairs).**

| **Run** | **Date** | **QC Lot** | **PC U1 (ng/mL)** | **U1 % Mid** | **PC U2 (ng/mL)** | **U2 % Mid** | **Status** |
| --- | --- | --- | --- | --- | --- | --- | --- |
| RUN 1 | 2023.11.23 | 66159090/66159290 | 5.57 | 93.0% | 2.25 | 91.5% | Pass |
| RUN 1 | 2023.11.23 | 66159090/66159290 | 5.63 | 94.0% | 2.34 | 95.1% | Pass |
| RUN 2 | 2023.11.24 | 66159090/66159290 | 5.69 | 95.0% | 2.33 | 94.7% | Pass |
| RUN 2 | 2023.11.24 | 66159090/66159290 | 5.79 | 96.7% | 2.35 | 95.5% | Pass |
| RUN 3 | 2023.11.27 | 62899990/62900190 | 5.74 | 96.0% | 2.36 | 93.7% | Pass |
| RUN 3 | 2023.11.27 | 62899990/62900190 | 5.92 | 99.0% | 2.4 | 95.2% | Pass |
| RUN 4 | 2023.11.28 | 62899990/62900190 | 5.85 | 97.8% | 2.46 | 97.6% | Pass |
| RUN 4 | 2023.11.28 | 62899990/62900190 | 6.16 | 103.0% | 2.55 | 101.2% | Pass |
| RUN 5 | 2023.11.29 | 62899990/62900190 | 6.17 | 103.2% | 2.58 | 102.4% | Pass |
| RUN 5 | 2023.11.29 | 62899990/62900190 | 6.26 | 104.7% | 2.56 | 101.6% | Pass |
| RUN 6 | 2023.11.29 | 62899990/62900190 | 5.82 | 97.3% | 2.44 | 96.8% | Pass |
| RUN 6 | 2023.11.29 | 62899990/62900190 | 5.93 | 99.2% | 2.46 | 97.6% | Pass |
| RUN 7 | 2023.12.04 | 62899990/62900190 | 6.28 | 105.0% | 2.59 | 102.8% | Pass |
| RUN 7 | 2023.12.04 | 62899990/62900190 | 6.24 | 104.3% | 2.65 | 105.2% | Pass |
| RUN 9 | 2023.12.27 | 66159090/66159290 | 6.07 | 101.3% | 2.54 | 103.2% | Pass |
| RUN 9 | 2023.12.27 | 66159090/66159290 | 6.04 | 100.8% | 2.49 | 101.2% | Pass |
| RUN 10 | 2023.12.28 | 66159090/66159290 | 6.08 | 101.5% | 2.45 | 99.6% | Pass |
| RUN 10 | 2023.12.28 | 66159090/66159290 | 6.2 | 103.5% | 2.52 | 102.4% | Pass |
| RUN 11 | 2024.02.26 | 66159090/66159290 | 6.54 | 109.2% | 2.7 | 109.8% | Pass |
| RUN 11 | 2024.02.26 | 66159090/66159290 | 6.36 | 106.2% | 2.68 | 108.9% | Pass |
| RUN 12 | 2024.03.05 | 66159090/66159290 | 6.59 | 110.0% | 2.7 | 109.8% | Pass |
| RUN 12 | 2024.03.05 | 66159090/66159290 | 6.45 | 107.7% | 2.7 | 109.8% | Pass |
| RUN 13 | 2024.03.06 | 66159090/66159290 | 5.56 | 92.8% | 2.33 | 94.7% | Pass |
| RUN 13 | 2024.03.06 | 66159090/66159290 | 5.7 | 95.2% | 2.34 | 95.1% | Pass |
| RUN 14 | 2024.03.14 | 66159090/66159290 | 5.71 | 95.3% | 2.23 | 90.7% | Pass |
| RUN 14 | 2024.03.14 | 66159090/66159290 | 5.79 | 96.7% | 2.35 | 95.5% | Pass |
| RUN 15 | 2024.03.27 | 66159090/66159290 | 5.69 | 95.0% | 2.33 | 94.7% | Pass |
| RUN 15 | 2024.03.27 | 66159090/66159290 | 5.87 | 98.0% | 2.4 | 97.6% | Pass |
| RUN 16 | 2024.04.10 | 66159090/66159290 | 5.68 | 94.8% | 2.28 | 92.7% | Pass |
| RUN 16 | 2024.04.10 | 66159090/66159290 | 5.83 | 97.3% | 2.41 | 98.0% | Pass |
| RUN 18 | 2024.04.16 | 66159090/66159290 | 5.69 | 95.0% | 2.25 | 91.5% | Pass |
| RUN 18 | 2024.04.16 | 66159090/66159290 | 5.72 | 95.5% | 2.34 | 95.1% | Pass |
| RUN 19 | 2024.05.28 | 66159090/66159290 | 5.82 | 97.2% | 2.35 | 95.5% | Pass |
| RUN 19 | 2024.05.28 | 66159090/66159290 | 5.84 | 97.5% | 2.28 | 92.7% | Pass |
| RUN 20 | 2024.06.13 | 66159090/66159290 | 5.68 | 94.8% | 2.31 | 93.9% | Pass |
| RUN 20 | 2024.06.13 | 66159090/66159290 | 5.8 | 96.8% | 2.26 | 91.9% | Pass |
| RUN 21 | 2024.06.18 | 66159090/66159290 | 5.72 | 95.5% | 2.25 | 91.5% | Pass |
| RUN 21 | 2024.06.18 | 66159090/66159290 | 5.74 | 95.8% | 2.21 | 89.8% | Pass |
| RUN 22 | 2024.06.19 | 66159090/66159290 | 5.83 | 97.3% | 2.29 | 93.1% | Pass |
| RUN 22 | 2024.06.19 | 66159090/66159290 | 5.79 | 96.7% | 2.33 | 94.7% | Pass |
| RUN 23 | 2024.06.26 | 66159090/66159290 | 5.76 | 96.2% | 2.32 | 94.3% | Pass |
| RUN 23 | 2024.06.26 | 66159090/66159290 | 5.81 | 97.0% | 2.22 | 90.2% | Pass |
| RUN 24 | 2024.07.19 | 66159090/66159290 | 5.64 | 94.2% | 2.22 | 90.2% | Pass |
| RUN 24 | 2024.07.19 | 66159090/66159290 | 5.71 | 95.3% | 2.25 | 91.5% | Pass |
| RUN 25 | 2024.09.18 | 66159090/66159290 | 5.68 | 94.8% | 2.26 | 91.9% | Pass |
| RUN 25 | 2024.09.18 | 66159090/66159290 | 5.55 | 92.7% | 2.22 | 90.2% | Pass |
| RUN 26 | 2025.02.06 | 75463490/75463590 | 5.6 | 97.9% | 2.41 | 100.0% | Pass |
| RUN 26 | 2025.02.06 | 75463490/75463590 | 5.73 | 100.2% | 2.48 | 102.9% | Pass |
| RUN 27 | 2025.02.08 | 75463490/75463590 | 6.04 | 105.6% | 2.53 | 105.0% | Pass |
| RUN 27 | 2025.02.08 | 75463490/75463590 | 6.02 | 105.2% | 2.4 | 99.6% | Pass |
| RUN 28 | 2025.06.13 | 75463490/75463590 | 5.81 | 101.6% | 2.39 | 99.2% | Pass |
| RUN 28 | 2025.06.13 | 75463490/75463590 | 5.78 | 101.0% | 2.5 | 103.7% | Pass |

*All 104 determinations fell within lot-specific manufacturer target ranges.*

**Table S6. Longitudinal bracketing QC data for human serum PRL (23 valid runs, 46 pairs).**

| **Run** | **Date** | **QC Lot** | **PC U1 (μIU/mL)** | **U1 % Mid** | **PC U2 (μIU/mL)** | **U2 % Mid** | **Status** |
| --- | --- | --- | --- | --- | --- | --- | --- |
| RUN 1 | 2023.11.23 | 66159090/66159290 | 240.6 | 100.2% | 891.0 | 97.7% | Pass |
| RUN 1 | 2023.11.23 | 66159090/66159290 | 253.7 | 105.7% | 914.6 | 100.3% | Pass |
| RUN 2 | 2023.11.24 | 66159090/66159290 | 242.5 | 101.0% | 887.6 | 97.3% | Pass |
| RUN 2 | 2023.11.24 | 66159090/66159290 | 244.7 | 102.0% | 926.5 | 101.6% | Pass |
| RUN 3 | 2023.11.27 | 62899990/62900190 | 236.9 | 96.7% | 831.1 | 95.5% | Pass |
| RUN 3 | 2023.11.27 | 62899990/62900190 | 240.6 | 98.2% | 852.9 | 98.0% | Pass |
| RUN 4 | 2023.11.28 | 62899990/62900190 | 236.2 | 96.4% | 827.9 | 95.2% | Pass |
| RUN 4 | 2023.11.28 | 62899990/62900190 | 240.7 | 98.2% | 828.6 | 95.2% | Pass |
| RUN 5 | 2023.11.29 | 62899990/62900190 | 237.6 | 97.0% | 822.3 | 94.5% | Pass |
| RUN 5 | 2023.11.29 | 62899990/62900190 | 242.5 | 99.0% | 836.7 | 96.2% | Pass |
| RUN 6 | 2023.11.29 | 62899990/62900190 | 235.8 | 96.2% | 834.3 | 95.9% | Pass |
| RUN 6 | 2023.11.29 | 62899990/62900190 | 248.4 | 101.4% | 889.1 | 102.2% | Pass |
| RUN 7 | 2023.12.04 | 62899990/62900190 | 241.6 | 98.6% | 831.0 | 95.5% | Pass |
| RUN 7 | 2023.12.04 | 62899990/62900190 | 249.9 | 102.0% | 875.0 | 100.6% | Pass |
| RUN 8 | 2023.12.15 | 62899990/62900190 | 238.5 | 97.3% | 893.0 | 102.6% | Pass |
| RUN 8 | 2023.12.15 | 62899990/62900190 | 244.9 | 100.0% | 889.3 | 102.2% | Pass |
| RUN 9 | 2023.12.27 | 66159090/66159290 | 244.9 | 102.0% | 899.6 | 98.6% | Pass |
| RUN 9 | 2023.12.27 | 66159090/66159290 | 250.3 | 104.3% | 921.5 | 101.0% | Pass |
| RUN 10 | 2023.12.28 | 66159090/66159290 | 246.6 | 102.8% | 916.1 | 100.5% | Pass |
| RUN 10 | 2023.12.28 | 66159090/66159290 | 254.4 | 106.0% | 939.1 | 103.0% | Pass |
| RUN 11 | 2024.02.26 | 66159090/66159290 | 241.9 | 100.8% | 907.3 | 99.5% | Pass |
| RUN 11 | 2024.02.26 | 66159090/66159290 | 241.5 | 100.6% | 908.2 | 99.6% | Pass |
| RUN 12 | 2024.03.05 | 66159090/66159290 | 247.0 | 102.9% | 926.6 | 101.6% | Pass |
| RUN 12 | 2024.03.05 | 66159090/66159290 | 243.8 | 101.6% | 918.0 | 100.7% | Pass |
| RUN 13 | 2024.03.06 | 66159090/66159290 | 242.6 | 101.1% | 914.2 | 100.2% | Pass |
| RUN 13 | 2024.03.06 | 66159090/66159290 | 244.9 | 102.0% | 908.1 | 99.6% | Pass |
| RUN 14 | 2024.03.14 | 66159090/66159290 | 251.9 | 105.0% | 897.9 | 98.5% | Pass |
| RUN 14 | 2024.03.14 | 66159090/66159290 | 252.7 | 105.3% | 947.7 | 103.9% | Pass |
| RUN 15 | 2024.03.27 | 66159090/66159290 | 246.0 | 102.5% | 887.5 | 97.3% | Pass |
| RUN 15 | 2024.03.27 | 66159090/66159290 | 254.0 | 105.8% | 925.7 | 101.5% | Pass |
| RUN 16 | 2024.04.10 | 66159090/66159290 | 243.1 | 101.3% | 916.0 | 100.4% | Pass |
| RUN 16 | 2024.04.10 | 66159090/66159290 | 251.5 | 104.8% | 968.1 | 106.2% | Pass |
| RUN 18 | 2024.04.16 | 66159090/66159290 | 238.5 | 99.4% | 889.7 | 97.5% | Pass |
| RUN 18 | 2024.04.16 | 66159090/66159290 | 254.0 | 105.8% | 932.0 | 102.2% | Pass |
| RUN 19 | 2024.05.28 | 66159090/66159290 | 236.4 | 98.5% | 857.4 | 94.0% | Pass |
| RUN 19 | 2024.05.28 | 66159090/66159290 | 241.2 | 100.5% | 891.1 | 97.7% | Pass |
| RUN 20 | 2024.06.13 | 66159090/66159290 | 240.2 | 100.1% | 889.3 | 97.5% | Pass |
| RUN 20 | 2024.06.13 | 66159090/66159290 | 239.9 | 100.0% | 883.9 | 96.9% | Pass |
| RUN 25 | 2024.09.18 | 66159090/66159290 | 233.8 | 97.4% | 852.9 | 93.5% | Pass |
| RUN 25 | 2024.09.18 | 66159090/66159290 | 240.2 | 100.1% | 866.2 | 95.0% | Pass |
| RUN 26 | 2025.02.06 | 75463490/75463590 | 254.5 | 97.9% | 959.4 | 100.2% | Pass |
| RUN 26 | 2025.02.06 | 75463490/75463590 | 253.5 | 97.5% | 955.9 | 99.8% | Pass |
| RUN 27 | 2025.02.08 | 75463490/75463590 | 246.6 | 94.8% | 908.0 | 94.8% | Pass |
| RUN 27 | 2025.02.08 | 75463490/75463590 | 242.9 | 93.4% | 902.9 | 94.2% | Pass |
| RUN 28 | 2025.06.13 | 75463490/75463590 | 242.8 | 93.4% | 902.1 | 94.2% | Pass |
| RUN 28 | 2025.06.13 | 75463490/75463590 | 245.9 | 94.6% | 917.3 | 95.8% | Pass |

*All 92 determinations fell within lot-specific manufacturer target ranges.*

**Table S7. Five-day precision and accuracy raw replicate data for PC U1 across all six hormones.**

| **Analyte (Unit)** | **Replicate** | **RUN 1** | **RUN 2** | **RUN 3** | **RUN 4** | **RUN 5** | **Inter-Mean** | **Inter-SD** | **Inter-%CV** |
| --- | --- | --- | --- | --- | --- | --- | --- | --- | --- |
| FSH (mIU/mL) | Rep 1 | 25.97 | 26.13 | 25.53 | 25.92 | 26.58 | 26.32 | 0.47 | 1.77% |
|  | Rep 2 | 26.17 | 26.43 | 25.69 | 26.63 | 27.1 |  |  |  |
|  | Rep 3 | 26.77 | 26.29 | 26.37 | 26.14 | 27.12 |  |  |  |
|  | Intra %CV | 1.58% | 0.57% | 1.72% | 1.39% | 1.14% |  |  |  |
| LH (mIU/mL) | Rep 1 | 11.08 | 11.13 | 11.2 | 11.24 | 11.16 | 11.22 | 0.13 | 1.18% |
|  | Rep 2 | 11.21 | 11.33 | 11.07 | 11.31 | 11.35 |  |  |  |
|  | Rep 3 | 11.08 | 11.19 | 11.1 | 11.41 | 11.51 |  |  |  |
|  | Intra %CV | 0.67% | 0.91% | 0.61% | 0.75% | 1.55% |  |  |  |
| E2 (pg/mL) | Rep 1 | 84.93 | 92.44 | 90.91 | 91.94 | 92.53 | 90.24 | 2.60 | 2.88% |
|  | Rep 2 | 91.8 | 92.47 | 85.89 | 91.41 | 86.8 |  |  |  |
|  | Rep 3 | 91.61 | 90.43 | 87.48 | 90.86 | 92.08 |  |  |  |
|  | Intra %CV | 4.37% | 1.27% | 2.91% | 0.59% | 3.52% |  |  |  |
| P (ng/mL) | Rep 1 | 7.23 | 7.38 | 7.28 | 7.45 | 7.29 | 7.37 | 0.15 | 2.04% |
|  | Rep 2 | 7.21 | 7.21 | 7.42 | 7.19 | 7.25 |  |  |  |
|  | Rep 3 | 7.54 | 7.34 | 7.61 | 7.63 | 7.51 |  |  |  |
|  | Intra %CV | 2.53% | 1.22% | 2.23% | 2.98% | 1.90% |  |  |  |
| T (ng/mL) | Rep 1 | 5.7 | 5.79 | 5.75 | 5.86 | 5.9 | 5.71 | 0.11 | 1.93% |
|  | Rep 2 | 5.51 | 5.57 | 5.64 | 5.65 | 5.69 |  |  |  |
|  | Rep 3 | 5.56 | 5.72 | 5.75 | 5.79 | 5.78 |  |  |  |
|  | Intra %CV | 1.76% | 1.97% | 1.11% | 1.85% | 1.82% |  |  |  |
| PRL (μIU/mL) | Rep 1 | 246.6 | 238.9 | 236.4 | 239.5 | 241.8 | 242.35 | 5.29 | 2.19% |
|  | Rep 2 | 251.4 | 241.6 | 235.3 | 240.1 | 245.7 |  |  |  |
|  | Rep 3 | 250.4 | 237.4 | 236.6 | 248.9 | 244.6 |  |  |  |
|  | Intra %CV | 1.02% | 0.89% | 0.30% | 2.17% | 0.82% |  |  |  |

*Acceptance criteria: intra-assay and inter-assay %CV <= 10% and all values within lot-specific target ranges.*

**Table S8. Five-day precision and accuracy raw replicate data for PC U2 across all six hormones.**

| **Analyte (Unit)** | **Replicate** | **RUN 1** | **RUN 2** | **RUN 3** | **RUN 4** | **RUN 5** | **Inter-Mean** | **Inter-SD** | **Inter-%CV** |
| --- | --- | --- | --- | --- | --- | --- | --- | --- | --- |
| FSH (mIU/mL) | Rep 1 | 51.54 | 51.16 | 51.04 | 52.21 | 52.96 | 51.89 | 0.89 | 1.71% |
|  | Rep 2 | 52.95 | 51.65 | 50.71 | 52.14 | 53.04 |  |  |  |
|  | Rep 3 | 52.14 | 50.97 | 50.62 | 52.01 | 53.26 |  |  |  |
|  | Intra %CV | 1.36% | 0.68% | 0.44% | 0.19% | 0.29% |  |  |  |
| LH (mIU/mL) | Rep 1 | 49.62 | 48.76 | 48.39 | 50.24 | 50.55 | 49.83 | 0.61 | 1.23% |
|  | Rep 2 | 50.18 | 49.69 | 49.57 | 50.15 | 50.49 |  |  |  |
|  | Rep 3 | 50.12 | 49.93 | 49.36 | 50.05 | 50.31 |  |  |  |
|  | Intra %CV | 0.62% | 1.25% | 1.28% | 0.19% | 0.25% |  |  |  |
| E2 (pg/mL) | Rep 1 | 487.4 | 473.7 | 439.6 | 480.5 | 486.1 | 481.08 | 23.96 | 4.98% |
|  | Rep 2 | 500.0 | 490.9 | 474.3 | 487.0 | 495.3 |  |  |  |
|  | Rep 3 | 504.2 | 509.2 | 417.1 | 484.6 | 486.3 |  |  |  |
|  | Intra %CV | 1.76% | 3.61% | 6.49% | 0.68% | 1.07% |  |  |  |
| P (ng/mL) | Rep 1 | 18.64 | 18.3 | 18.47 | 18.57 | 18.54 | 18.71 | 0.30 | 1.60% |
|  | Rep 2 | 19.29 | 18.69 | 19.2 | 18.94 | 18.93 |  |  |  |
|  | Rep 3 | 18.84 | 18.25 | 18.82 | 18.73 | 18.48 |  |  |  |
|  | Intra %CV | 1.76% | 1.31% | 1.94% | 0.99% | 1.31% |  |  |  |
| T (ng/mL) | Rep 1 | 2.36 | 2.32 | 2.28 | 2.35 | 2.45 | 2.35 | 0.05 | 2.20% |
|  | Rep 2 | 2.29 | 2.37 | 2.31 | 2.33 | 2.44 |  |  |  |
|  | Rep 3 | 2.3 | 2.32 | 2.34 | 2.31 | 2.4 |  |  |  |
|  | Intra %CV | 1.63% | 1.24% | 1.30% | 0.86% | 1.09% |  |  |  |
| PRL (μIU/mL) | Rep 1 | 925.6 | 909.9 | 893.2 | 904.0 | 932.8 | 914.87 | 17.58 | 1.92% |
|  | Rep 2 | 935.2 | 920.5 | 890.5 | 903.0 | 924.8 |  |  |  |
|  | Rep 3 | 947.3 | 906.4 | 900.1 | 896.7 | 933.0 |  |  |  |
|  | Intra %CV | 1.16% | 0.80% | 0.55% | 0.44% | 0.50% |  |  |  |

*Acceptance criteria: intra-assay and inter-assay %CV <= 10% and all values within lot-specific target ranges.*

**Table S9. Facility relocation bridging raw data (Run 26, new GLP site, Lot 75463490/75463590).**

| **Analyte (Unit)** | **QC Level** | **Rep 1** | **Rep 2** | **Rep 3** | **Mean** | **SD** | **%CV** | **Target Range** | **Status** |
| --- | --- | --- | --- | --- | --- | --- | --- | --- | --- |
| FSH (mIU/mL) | PC U1 | 23.8 | 23.63 | 23.91 | 23.78 | 0.14 | 0.59% | 15.8–29.4 | Pass |
|  | PC U2 | 51.76 | 52.63 | 51.63 | 52.01 | 0.54 | 1.05% | 34.7–64.5 | Pass |
| LH (mIU/mL) | PC U1 | 10.09 | 10.17 | 10.25 | 10.17 | 0.08 | 0.79% | 7.64–11.7 | Pass |
|  | PC U2 | 50.15 | 50.17 | 50.21 | 50.18 | 0.03 | 0.06% | 38.4–58.8 | Pass |
| E2 (pg/mL) | PC U1 | 90.99 | 94.59 | 94.84 | 93.47 | 2.15 | 2.30% | 65.9–122.0 | Pass |
|  | PC U2 | 517.8 | 491.4 | 528.3 | 512.50 | 19.01 | 3.71% | 378.0–702.0 | Pass |
| P (ng/mL) | PC U1 | 8.23 | 8.05 | 8.06 | 8.11 | 0.10 | 1.25% | 6.48–9.92 | Pass |
|  | PC U2 | 19.77 | 20.28 | 19.96 | 20.00 | 0.26 | 1.29% | 16.0–24.4 | Pass |
| T (ng/mL) | PC U1 | 6.03 | 5.74 | 5.73 | 5.83 | 0.17 | 2.92% | 4.0–7.44 | Pass |
|  | PC U2 | 2.38 | 2.42 | 2.39 | 2.40 | 0.02 | 0.87% | 1.69–3.13 | Pass |
| PRL (μIU/mL) | PC U1 | 258.3 | 259.6 | 256.2 | 258.03 | 1.72 | 0.66% | 205.0–315.0 | Pass |
|  | PC U2 | 950.1 | 957.8 | 972.2 | 960.03 | 11.22 | 1.17% | 757.0–1159.0 | Pass |

*Acceptance criteria: intra-run %CV <= 10% and all replicates within manufacturer target ranges.*

**Table S10. Ten-fold dilution linearity raw data for E2, PRL, and P (Run 8, PC U2, Lot 62899990/62900190).**

| **Analyte (Unit)** | **Diluent** | **Replicate** | **Measured (10× Diluted)** | **Back-Calculated** | **Mean ± SD** | **%CV** | **PC U2 Target Range** |
| --- | --- | --- | --- | --- | --- | --- | --- |
| E2 (pg/mL) | Diluent MultiAssay | Rep 1 | 56.96 | 569.6 | 589.74 ± 13.18 | 2.24% | 370.0–688.0 |
|  |  | Rep 2 | 59.61 | 596.1 |  |  |  |
|  |  | Rep 3 | 58.37 | 583.7 |  |  |  |
|  |  | Rep 4 | 59.68 | 596.8 |  |  |  |
|  |  | Rep 5 | 60.25 | 602.5 |  |  |  |
| PRL (μIU/mL) | Diluent Universal | Rep 1 | 78.63 | 786.3 | 796.58 ± 15.50 | 1.95% | 687.0–1053.0 |
|  |  | Rep 2 | 78.44 | 784.4 |  |  |  |
|  |  | Rep 3 | 81.62 | 816.2 |  |  |  |
|  |  | Rep 4 | 78.54 | 785.4 |  |  |  |
|  |  | Rep 5 | 81.06 | 810.6 |  |  |  |
| P (ng/mL) | Diluent Estradiol/Progesterone | Rep 1 | 1.6 | 16.0 | 15.82 ± 0.31 | 1.97% | 15.4–23.6 |
|  |  | Rep 2 | 1.53 | 15.3 |  |  |  |
|  |  | Rep 3 | 1.58 | 15.8 |  |  |  |
|  |  | Rep 4 | 1.61 | 16.1 |  |  |  |
|  |  | Rep 5 | 1.59 | 15.9 |  |  |  |

*Acceptance criteria: %CV <= 20% and back-calculated mean within lot-specific PC U2 target range.*

**Table S11. Authentic human serum stability (%Bias vs. baseline) for FSH, LH, E2, and PRL at −60 °C to −90 °C and 24 h ambient (n = 5 donors).**

| **Donor** | **Analyte** | **Baseline** | **24h RT** | **6d** | **29d** | **30d** | **89d** | **98d rep1** | **98d rep2** | **FT1 91d** | **182d** |
| --- | --- | --- | --- | --- | --- | --- | --- | --- | --- | --- | --- |
| Donor 1 | E2 | 20.09 | 18.16 (-9.61%) | 23.21 (+15.53%) | 28.75 (+43.11%*) | 25.06 (+24.74%) | 21.8 (+8.51%) | 21.82 (+8.61%) | 17.66 (-12.10%) | 21.82 (+8.61%) | 22.46 (+11.80%) |
| Donor 1 | FSH | 7.01 | 6.9 (-1.57%) | 6.76 (-3.57%) | 6.46 (-7.85%) | 6.48 (-7.56%) | 6.37 (-9.13%) | 6.52 (-6.99%) | 6.81 (-2.85%) | 6.61 (-5.71%) | 6.71 (-4.28%) |
| Donor 1 | LH | 6.47 | 6.51 (+0.62%) | 6.45 (-0.31%) | 6.27 (-3.09%) | 6.31 (-2.47%) | 6.22 (-3.86%) | 6.33 (-2.16%) | 6.41 (-0.93%) | 6.61 (+2.16%) | 6.49 (+0.31%) |
| Donor 1 | PRL | 218.6 | 207.4 (-5.12%) | 210.3 (-3.80%) | 207.1 (-5.26%) | 205.7 (-5.90%) | 220.4 (+0.82%) | 223.5 (+2.24%) | 225.6 (+3.20%) | 216.1 (-1.14%) | 206.8 (-5.40%) |
| Donor 2 | E2 | 115.1 | 102.7 (-10.77%) | 119.3 (+3.65%) | 118.6 (+3.04%) | 111.9 (-2.78%) | 116.0 (+0.78%) | 112.9 (-1.91%) | 110.4 (-4.08%) | 111.0 (-3.56%) | 107.0 (-7.04%) |
| Donor 2 | FSH | 2.83 | 2.8 (-1.06%) | 2.78 (-1.77%) | 2.75 (-2.83%) | 2.7 (-4.59%) | 2.68 (-5.30%) | 2.77 (-2.12%) | 2.74 (-3.18%) | 2.76 (-2.47%) | 2.73 (-3.53%) |
| Donor 2 | LH | 3.36 | 3.29 (-2.08%) | 3.48 (+3.57%) | 3.37 (+0.30%) | 3.4 (+1.19%) | 3.32 (-1.19%) | 3.41 (+1.49%) | 3.46 (+2.98%) | 3.32 (-1.19%) | 3.43 (+2.08%) |
| Donor 2 | PRL | 337.8 | 325.0 (-3.79%) | 331.6 (-1.84%) | 334.1 (-1.10%) | 334.9 (-0.86%) | 342.8 (+1.48%) | 354.7 (+5.00%) | 354.3 (+4.88%) | 335.1 (-0.80%) | 334.5 (-0.98%) |
| Donor 3 | E2 | 34.22 | 32.96 (-3.68%) | 37.35 (+9.15%) | 40.6 (+18.64%) | 38.76 (+13.27%) | 33.03 (-3.48%) | 30.84 (-9.88%) | 32.55 (-4.88%) | 36.09 (+5.46%) | 34.2 (-0.06%) |
| Donor 3 | FSH | 6.01 | 5.94 (-1.16%) | 5.92 (-1.50%) | 5.79 (-3.66%) | 5.86 (-2.50%) | 5.62 (-6.49%) | 5.86 (-2.50%) | 5.83 (-3.00%) | 5.57 (-7.32%) | 5.85 (-2.66%) |
| Donor 3 | LH | 9.24 | 9.16 (-0.87%) | 9.4 (+1.73%) | 8.96 (-3.03%) | 9.06 (-1.95%) | 8.88 (-3.90%) | 9.34 (+1.08%) | 9.48 (+2.60%) | 8.69 (-5.95%) | 9.32 (+0.87%) |
| Donor 3 | PRL | 296.3 | 285.1 (-3.78%) | 291.9 (-1.48%) | 283.8 (-4.22%) | 290.7 (-1.89%) | 303.1 (+2.29%) | 311.0 (+4.96%) | 315.4 (+6.45%) | 278.0 (-6.18%) | 301.4 (+1.72%) |
| Donor 4 | E2 | 30.16 | 25.53 (-15.35%) | 36.2 (+20.03%) | 36.26 (+20.23%) | 34.42 (+14.12%) | 29.45 (-2.35%) | 26.3 (-12.80%) | 31.17 (+3.35%) | 33.51 (+11.11%) | 30.49 (+1.09%) |
| Donor 4 | FSH | 8.75 | 8.54 (-2.40%) | 8.83 (+0.91%) | 8.28 (-5.37%) | 8.7 (-0.57%) | 8.15 (-6.86%) | 8.27 (-5.49%) | 8.05 (-8.00%) | 8.34 (-4.69%) | 8.35 (-4.57%) |
| Donor 4 | LH | 8.34 | 8.26 (-0.96%) | 8.78 (+5.28%) | 8.2 (-1.68%) | 9.26 (+11.03%) | 8.25 (-1.08%) | 8.04 (-3.60%) | 7.95 (-4.68%) | 8.44 (+1.20%) | 8.05 (-3.48%) |
| Donor 4 | PRL | 175.1 | 168.6 (-3.71%) | 189.6 (+8.28%) | 170.1 (-2.86%) | 192.4 (+9.88%) | 179.8 (+2.68%) | 169.0 (-3.48%) | 167.5 (-4.34%) | 178.5 (+1.94%) | 159.1 (-9.14%) |
| Donor 5 | E2 | 56.77 | 52.78 (-7.03%) | 60.99 (+7.43%) | 63.93 (+12.61%) | 64.2 (+13.09%) | 61.31 (+8.00%) | 57.14 (+0.65%) | 59.39 (+4.62%) | 59.8 (+5.34%) | 54.09 (-4.72%) |
| Donor 5 | FSH | 3.55 | 3.55 (+0.00%) | 3.59 (+1.13%) | 3.43 (-3.38%) | 3.57 (+0.56%) | 3.49 (-1.69%) | 3.41 (-3.94%) | 3.48 (-1.97%) | 3.45 (-2.82%) | 3.52 (-0.85%) |
| Donor 5 | LH | 5.18 | 5.01 (-3.28%) | 6.04 (+16.60%) | 5.17 (-0.19%) | 8.37 (+61.58%*) | 8.3 (+60.23%*) | 7.05 (+36.10%*) | 7.05 (+36.10%*) | 4.14 (-20.08%) | 7.1 (+37.07%*) |
| Donor 5 | PRL | 736.5 | 713.4 (-3.14%) | 727.7 (-1.19%) | 742.3 (+0.79%) | 727.3 (-1.25%) | 753.1 (+2.25%) | 747.6 (+1.51%) | 759.9 (+3.18%) | 738.4 (+0.26%) | 694.7 (-5.68%) |

*Values shown as Measured Concentration (%Bias vs. Baseline). *Denotes individual donor bias exceeding ±25%; acceptance criterion (>=67%, >=4/5 donors within ±25%) was met at every timepoint.*

**Table S12. Authentic human serum stability (%Bias vs. baseline) for FSH, LH, E2, and PRL at −15 °C to −30 °C and FT+100 d (n = 5 donors).**

| **Donor** | **Analyte** | **Baseline** | **7d** | **34d** | **40d rep1** | **40d rep2** | **98d** | **196d** | **FT1 100d** |
| --- | --- | --- | --- | --- | --- | --- | --- | --- | --- |
| Donor 1 | E2 | 26.26 | 26.82 (+2.13%) | 26.84 (+2.21%) | 23.67 (-9.86%) | 25.88 (-1.45%) | 24.37 (-7.20%) | 21.74 (-17.21%) | 21.85 (-30.39%*) |
| Donor 1 | FSH | 6.56 | 6.58 (+0.30%) | 7.05 (+7.47%) | 7.46 (+13.72%) | 7.5 (+14.33%) | 6.83 (+4.12%) | 6.77 (+3.20%) | 6.6 (+4.76%) |
| Donor 1 | LH | 6.34 | 6.4 (+0.95%) | 6.39 (+0.79%) | 6.98 (+10.09%) | 7.02 (+10.73%) | 5.61 (-11.51%) | 5.44 (-14.20%) | 6.47 (+3.19%) |
| Donor 1 | PRL | 221.9 | 217.2 (-2.12%) | 224.5 (+1.17%) | 240.0 (+8.16%) | 241.2 (+8.70%) | 210.1 (-5.32%) | 205.3 (-7.48%) | 191.7 (+0.84%) |
| Donor 2 | E2 | 122.7 | 121.2 (-1.22%) | 116.3 (-5.22%) | 120.3 (-1.96%) | 122.9 (+0.16%) | 110.1 (-10.27%) | 108.4 (-11.65%) | 118.6 (-10.15%) |
| Donor 2 | FSH | 2.73 | 2.76 (+1.10%) | 2.91 (+6.59%) | 3.07 (+12.45%) | 3.12 (+14.29%) | 2.77 (+1.47%) | 2.69 (-1.47%) | 2.75 (+5.36%) |
| Donor 2 | LH | 3.33 | 3.4 (+2.10%) | 3.39 (+1.80%) | 3.58 (+7.51%) | 3.71 (+11.41%) | 2.97 (-10.81%) | 2.89 (-13.21%) | 3.34 (+2.45%) |
| Donor 2 | PRL | 348.6 | 351.7 (+0.89%) | 361.1 (+3.59%) | 371.1 (+6.45%) | 381.0 (+9.29%) | 333.3 (-4.39%) | 321.7 (-7.72%) | 318.7 (+2.08%) |
| Donor 3 | E2 | 41.84 | 40.14 (-4.06%) | 37.66 (-9.99%) | 37.47 (-10.44%) | 39.78 (-4.92%) | 38.02 (-9.13%) | 33.64 (-19.60%) | 38.08 (-17.90%) |
| Donor 3 | FSH | 5.83 | 5.87 (+0.69%) | 6.16 (+5.66%) | 6.87 (+17.84%) | 6.72 (+15.27%) | 5.86 (+0.51%) | 5.86 (+0.51%) | 5.44 (-2.51%) |
| Donor 3 | LH | 9.17 | 9.28 (+1.20%) | 9.25 (+0.87%) | 10.24 (+11.67%) | 10.1 (+10.14%) | 8.2 (-10.58%) | 8.01 (-12.65%) | 9.6 (+2.56%) |
| Donor 3 | PRL | 311.3 | 320.0 (+2.79%) | 311.6 (+0.10%) | 347.7 (+11.69%) | 354.0 (+13.72%) | 303.3 (-2.57%) | 293.2 (-5.81%) | 276.7 (+1.06%) |
| Donor 4 | E2 | 35.25 | 36.08 (+2.35%) | 34.92 (-0.94%) | 32.75 (-7.09%) | 34.44 (-2.30%) | 29.87 (-15.26%) | 31.94 (-9.39%) | 35.43 (-16.46%) |
| Donor 4 | FSH | 8.04 | 8.24 (+2.49%) | 8.64 (+7.46%) | 9.59 (+19.28%) | 9.5 (+18.16%) | 8.4 (+4.48%) | 8.38 (+4.23%) | 8.47 (+5.61%) |
| Donor 4 | LH | 7.87 | 8.0 (+1.65%) | 8.01 (+1.78%) | 8.71 (+10.67%) | 8.72 (+10.80%) | 6.94 (-11.82%) | 6.81 (-13.47%) | 8.66 (-0.69%) |
| Donor 4 | PRL | 164.6 | 168.9 (+2.61%) | 166.2 (+0.97%) | 178.1 (+8.20%) | 175.3 (+6.50%) | 161.9 (-1.64%) | 155.8 (-5.35%) | 165.9 (-1.07%) |
| Donor 5 | E2 | 65.78 | 65.07 (-1.08%) | 61.01 (-7.25%) | 63.96 (-2.77%) | 62.99 (-4.24%) | 56.46 (-14.17%) | 55.7 (-15.32%) | 60.5 (-13.17%) |
| Donor 5 | FSH | 3.42 | 3.51 (+2.63%) | 3.69 (+7.89%) | 4.06 (+18.71%) | 4.0 (+16.96%) | 3.55 (+3.80%) | 3.5 (+2.34%) | 3.4 (+3.66%) |
| Donor 5 | LH | 7.15 | 7.3 (+2.10%) | 6.95 (-2.80%) | 7.66 (+7.13%) | 7.49 (+4.76%) | 6.18 (-13.57%) | 6.1 (-14.69%) | 5.8 (-0.17%) |
| Donor 5 | PRL | 733.2 | 760.9 (+3.78%) | 737.7 (+0.61%) | 805.6 (+9.87%) | 790.5 (+7.82%) | 710.0 (-3.16%) | 685.3 (-6.53%) | 666.2 (-1.54%) |

*Values shown as Measured Concentration (%Bias vs. Baseline). *Denotes individual donor bias exceeding ±25%; acceptance criterion (>=67%, >=4/5 donors within ±25%) was met at every timepoint.*

**Table S13. Authentic human serum stability (%Bias vs. baseline) for P and T at −60 °C to −90 °C, 24 h ambient, and FT+138 d (n = 5 donors).**

| **Donor** | **Analyte** | **Baseline** | **24h RT** | **8d** | **31d** | **92d** | **233d** | **FT1 138d** |
| --- | --- | --- | --- | --- | --- | --- | --- | --- |
| Donor 1 | P | 12.63 | 13.08 (+3.56%) | 13.35 (+5.70%) | 12.98 (+2.77%) | 13.08 (+3.56%) | 13.11 (+3.80%) | 13.33 (+5.54%) |
| Donor 1 | T | 4.63 | 4.66 (+0.65%) | 4.69 (+1.30%) | 4.64 (+0.22%) | 4.64 (+0.22%) | 5.12 (+10.58%) | 5.11 (+10.37%) |
| Donor 2 | P | 14.16 | 14.29 (+0.92%) | 14.55 (+2.75%) | 14.27 (+0.78%) | 14.74 (+4.10%) | 14.55 (+2.75%) | 14.37 (+1.48%) |
| Donor 2 | T | 4.27 | 4.2 (-1.64%) | 4.28 (+0.23%) | 4.08 (-4.45%) | 4.09 (-4.22%) | 4.71 (+10.30%) | 4.75 (+11.24%) |
| Donor 3 | P | 4.52 | 4.57 (+1.11%) | 4.74 (+4.87%) | 4.57 (+1.11%) | 4.69 (+3.76%) | 4.71 (+4.20%) | 4.49 (-0.66%) |
| Donor 3 | T | 4.36 | 4.45 (+2.06%) | 4.43 (+1.61%) | 4.41 (+1.15%) | 4.26 (-2.29%) | 4.88 (+11.93%) | 4.8 (+10.09%) |
| Donor 4 | P | 6.57 | 6.77 (+3.04%) | 7.02 (+6.85%) | 6.85 (+4.26%) | 6.83 (+3.96%) | 6.92 (+5.33%) | 6.86 (+4.41%) |
| Donor 4 | T | 3.53 | 3.47 (-1.70%) | 3.64 (+3.12%) | 3.54 (+0.28%) | 3.62 (+2.55%) | 4.0 (+13.31%) | 4.05 (+14.73%) |
| Donor 5 | P | 5.07 | 5.04 (-0.59%) | 5.06 (-0.20%) | 5.11 (+0.79%) | 5.06 (-0.20%) | 4.93 (-2.76%) | 4.96 (-2.17%) |
| Donor 5 | T | 5.23 | 5.5 (+5.16%) | 5.42 (+3.63%) | 5.44 (+4.02%) | 5.28 (+0.96%) | 5.66 (+8.22%) | 5.7 (+8.99%) |

*Values shown as Measured Concentration (%Bias vs. Baseline). *Denotes individual donor bias exceeding ±25%; acceptance criterion (>=67%, >=4/5 donors within ±25%) was met at every timepoint.*

**Table S14. Authentic human serum stability (%Bias vs. baseline) for P and T at −15 °C to −30 °C, 24 h ambient, and FT+138 d (n = 5 donors).**

| **Donor** | **Analyte** | **Baseline** | **24h RT** | **7d** | **30d** | **91d** | **231d** | **FT1 138d** |
| --- | --- | --- | --- | --- | --- | --- | --- | --- |
| Donor 1 | P | 12.21 | 11.77 (-3.60%) | 11.94 (-2.21%) | 12.52 (+2.54%) | 11.56 (-5.32%) | 12.96 (+6.14%) | 12.76 (+4.50%) |
| Donor 1 | T | 4.44 | 4.46 (+0.45%) | 4.48 (+0.90%) | 4.39 (-1.13%) | 4.36 (-1.80%) | 4.96 (+11.71%) | 5.02 (+13.06%) |
| Donor 2 | P | 13.48 | 13.54 (+0.45%) | 14.0 (+3.86%) | 13.52 (+0.30%) | 13.73 (+1.85%) | 14.14 (+4.90%) | 13.83 (+2.60%) |
| Donor 2 | T | 4.23 | 4.34 (+2.60%) | 4.26 (+0.71%) | 4.34 (+2.60%) | 4.18 (-1.18%) | 4.58 (+8.27%) | 4.45 (+5.20%) |
| Donor 3 | P | 4.53 | 4.67 (+3.09%) | 4.84 (+6.84%) | 4.62 (+1.99%) | 4.87 (+7.51%) | 4.73 (+4.42%) | 4.7 (+3.75%) |
| Donor 3 | T | 4.36 | 4.34 (-0.46%) | 4.3 (-1.38%) | 4.37 (+0.23%) | 4.28 (-1.83%) | 4.74 (+8.72%) | 4.67 (+7.11%) |
| Donor 4 | P | 7.21 | 7.09 (-1.66%) | 6.81 (-5.55%) | 7.31 (+1.39%) | 6.83 (-5.27%) | 7.36 (+2.08%) | 7.09 (-1.66%) |
| Donor 4 | T | 3.86 | 3.54 (-8.29%) | 3.79 (-1.81%) | 3.46 (-10.36%) | 3.8 (-1.55%) | 4.1 (+6.22%) | 3.84 (-0.52%) |
| Donor 5 | P | 5.09 | 5.1 (+0.20%) | 5.1 (+0.20%) | 5.15 (+1.18%) | 5.21 (+2.36%) | 5.11 (+0.39%) | 5.05 (-0.79%) |
| Donor 5 | T | 5.38 | 5.28 (-1.86%) | 5.42 (+0.74%) | 5.4 (+0.37%) | 5.3 (-1.49%) | 5.71 (+6.13%) | 5.73 (+6.51%) |

*Values shown as Measured Concentration (%Bias vs. Baseline). *Denotes individual donor bias exceeding ±25%; acceptance criterion (>=67%, >=4/5 donors within ±25%) was met at every timepoint.*
